# Cross-Disease Primary Outcomes in Geroscience Drug Trials and Validation of Language Models

**DOI:** 10.64898/2026.12.05.26369752

**Authors:** Bowen Xu, Jiaying Li

## Abstract

**Importance:** Trials of interventions that target aging mechanisms may register primary outcomes limited to a single disease or short-term pharmacology.

**Objective:** To estimate the proportion of confirmed aging-mechanism intervention–trial units with a cross-disease clinical primary outcome and to evaluate a fixed 2-model registry classification rule.

**Design, Setting, and Participants:** This preregistered cross-sectional study used the first publicly posted ClinicalTrials.gov record of registrations first posted from January 1, 2016, through December 31, 2025. Two human coders independently coded a stratified probability sample of 140 of 1850 main-frame registrations, followed by adjudication. A post hoc extension, registered before the sample was drawn, audited the 56 remaining model-flagged registrations and 20 randomly selected others. Analysis was performed in November and December 2026.

**Exposures:** Two fixed OpenAI model snapshots coded each record. A fixed rule required their agreement for an automatic positive.

**Main Outcomes and Measures:** A cross-disease clinical or broadly applicable functional outcome listed as a structured primary outcome for a confirmed aging-mechanism unit.

**Results:** In the preregistered audit, 3 of 10 confirmed aging-mechanism units had a cross-disease primary outcome (corrected proportion, 23.4%; NCT-level 95% compatible range, 0.58%-100%). Neither human coding axis met its agreement threshold (mechanism, 71.9%; κ = 0.407; outcome, 54.0%; κ = 0.435). The fixed rule detected 0 of 6 reference-positive cross-disease units. In the post hoc audit, agreement before adjudication was 92.7% (κ = 0.875) for mechanism and 86.6% (κ = 0.838) for outcome. Across both waves, which used different coding procedures, the 86 model-flagged registrations contained 39 confirmed aging-mechanism units, of which 6 (15.4%) had a cross-disease primary outcome (range under unknown assignments within documented rosters, 12.5%-21.4%). The exploratory full-frame NCT-level 95% compatible range was 1.1% to 94.9%.

**Conclusions and Relevance:** In the audited model-flagged registrations, a minority of confirmed aging-mechanism units registered a cross-disease clinical primary outcome; the proportion among registrations the models did not flag remains uncertain. The fixed dual-model rule automatically detected no verified cross-disease primary outcome and should not be used alone to rule out rare outcomes.

**Key Points:** *Question:* How often did drug trials that tested defined aging mechanisms register a cross-disease clinical primary outcome?

*Findings:* In this cross-sectional study of 1850 candidate registrations, a preregistered audit found a cross-disease primary outcome in 3 of 10 confirmed aging-mechanism units, with coder agreement below prespecified thresholds. After a post hoc extension completed the audit of the 86 model-flagged registrations, 6 of 39 such units across both waves (15.4%) had this outcome.

*Meaning:* In the audited registrations, a minority of aging-mechanism units registered a cross-disease primary outcome, and a fixed rule requiring 2 language models to agree automatically detected none.

## Introduction

Geroscience asks whether interventions directed at aging mechanisms can affect several diseases or preserve function across conditions.^1^ Testing that premise calls for outcomes that span diseases, and the choice of end points for such trials remains unsettled.^2^ A trial can test such an intervention while using an outcome specific to 1 disease, a pharmacokinetic measure, or a measure of general function. Describing these choices requires separating what a trial was designed to test from what it registered as its primary outcome.

A recent systematic review of 193 ongoing ClinicalTrials.gov trials of agents targeting hallmarks of aging found that 152 (79%) enrolled people with established age-related diseases and that 7 directly targeted aging or healthspan.^3^ That review classified trials by population and predominant hallmark. It did not classify the primary outcomes of the disease trials, describe restricting outcome extraction to the first publicly posted version, or report coder agreement statistics. It therefore did not quantify how often aging-mechanism trials register a primary outcome that spans diseases.

Registry histories allow investigators to examine a record as it was first made public.^4^ The first posted record sets an observable time point. It does not establish when investigators chose an outcome or whether an outcome changed during a trial.

Identifying an aging-mechanism strategy requires more than detecting a drug name. The same intervention can appear in trials that test an aging-linked mechanism, in trials directed at a single disease, or as background treatment.

We estimated the proportion of confirmed aging-mechanism intervention–trial units with a cross-disease clinical primary outcome in a frozen ClinicalTrials.gov candidate frame. We also measured the accuracy of 2 fixed language model snapshots, and of a fixed rule combining their outputs, against adjudication by 2 human coders.

## Methods

### Design and candidate frame

This cross-sectional study used public registry design fields and a preregistered finite-frame analysis (Open Science Framework [OSF] registration vpfmh).^5^ We followed the STROBE reporting guideline and applicable TRIPOD-LLM items.^6,7^ The study used only publicly available ClinicalTrials.gov registry records and did not involve human participants or identifiable private information as defined in the Common Rule (45 CFR part 46, subpart A); institutional review board approval and informed consent were therefore not sought. The frozen frame covered records first posted from January 1, 2016, through December 31, 2025, across recruitment statuses. The main frame combined an intervention pathway based on frozen candidate drug lists and an asset or legal-entity pathway tied to prespecified developers. We retained a disease-only diagnostic sample (knee osteoarthritis and Alzheimer disease) outside the main frame. Records found by more than 1 main-frame pathway were counted once.

We retrieved the first public version from the registry history.^4^ The primary-outcome classification used only that version. A discrepancy between the structured field and the narrative in the same first version triggered a separate flag.

### Intervention units and outcome definitions

The unit of analysis was the investigational drug or combination strategy within a trial. Repeated arms using the same strategy and variations in dose, frequency, or formulation did not create separate units. Placebo, routine care, procedure or behavior arms, and fixed background treatment were excluded. Decisions about the unit roster preceded mechanism and outcome adjudication.

The frozen manual classified a unit as M1 when the trial tested a predefined aging mechanism, dated or traceable evidence supported the direction of the pharmacologic effect, and the trial design examined that mechanism. Other units were classified as disease-oriented or pharmacologic development (M2), no identifiable mechanism (M_NONE), or insufficient evidence (M_UNKNOWN).

For each unit, we first judged which structured primary outcomes applied. E1a required at least 1 applicable primary outcome assessing 2 or more clinical disease domains, multimorbidity, general functional independence, or a global functional measure in an explicitly general aging or frailty design. The other categories were global biological aging measures (E1b); a single disease on the list of 92 age-related causes described by Chang and colleagues (E2),^8^ off that list (E3), or unmapped; safety, pharmacokinetic, or target-engagement outcomes only (E_SPK); other classifiable outcomes; and unknown. Units were aggregated in that order of priority. The primary analysis used the structured field, and consequential narrative conflicts were examined in a sensitivity analysis.

### Model coding and probability verification

Two OpenAI snapshots, gpt-5.4-2026-03-05 and gpt-5.2-2025-12-11, received the same frozen evidence in separate, stateless API calls through 2 accounts. Each call concerned 1 record, without browsing or external tools. Requests, raw responses, and source hashes were locked before sampling. The snapshots share a provider, and we did not assume independent errors.

The fixed rule required both models to agree on an aligned, source-compatible unit and field. Unresolved disagreements were recorded as DEFER. Exclusions, missing units, uncertain evidence, invalid responses, and DEFER were recorded separately, so that a missed confirmed positive could be counted without treating unclassifiable material as a known negative.

We stratified the main frame by frozen risk priority and retrieval pathway. Stratum 1 (5 registrations) contained registrations in which model output indicated both M1 and E1a for a candidate unit, from 1 model or across models under the frozen rule. Stratum 2 (81) contained other registrations in which either model indicated a possible M1 unit. We refer to these 86 as model-flagged registrations. Stratum 3 (1077) contained remaining registrations with other uncertainty signals, and stratum 4 (687) the rest. We sampled 140 registrations without replacement (5, 25, 30, and 80) and used the recorded conditional inclusion probabilities. The disease-only groups each contributed 5 audited registrations. The audit size was fixed before outcome verification.

### Human reference and agreement

A study investigator and a physician independently coded the same sample, using separate masked packages without model outputs, strata, pathway labels, or each other’s judgments. The physician used a machine-translated Chinese reading aid and an AI tool to polish the wording of free-text reasons; the classifications were made independently by the physician. The reviewers then discussed disagreements and jointly finalized the reference using the frozen evidence, without AI suggestions or polishing. Unresolved judgments remained unknown.

The prespecified reproducibility gate required at least 85% raw agreement and Cohen κ of at least 0.70 on each complete coding axis. Units were aligned by registered active-component strategy and by source arm and intervention evidence. An audit found an error in the original unit-alignment code; we reapplied the frozen rule before adjudication. We also report a prespecified sensitivity analysis merging the 3 single-disease outcome classes.

### Post hoc audit of the model-enriched subframe

The preregistered conditional expansion was triggered but was not authorized after independent review, because it was projected to add 0.26 to 0.29 M1 units and to change the interval little. After the first-wave results were known, we registered a post hoc targeted extension (OSF k8qdp) and then drew the new sample.^9^ The public OSF record shows registration at 12:32 AM on November 26, 2026, and the custody log shows that the draw began at 12:41 AM (Pacific time). The extension audited all 56 remaining model-flagged registrations, so that all 86 were verified by the human coders. To mask stratum membership, 11 of the 1047 and 9 of the 607 remaining registrations in strata 3 and 4 were drawn at random and interleaved. No new model calls were made.

The same 2 coders used the same manual, masking, independent locks, and 2-stage adjudication. They knew the aggregate first-wave results but not record-level model labels. Procedures differed in 2 ways. First, the list of 92 causes and its Medical Subject Headings crosswalk were available as standalone files only at adjudication in the first wave but during independent coding in the extension. Second, the physician used reading translation and AI polishing of free-text reasons in the first wave; in the extension, by the coders’ report, neither coder used translation or AI tools. We could not exclude an effect of these differences on unit linkage or outcome applicability. As prespecified in the extension protocol, we report results by wave and label totals across waves as mixed-procedure counts. The agreement gate applies to the first wave only.

### Statistical analysis

The target was the finite-frame proportion of confirmed M1 units with an E1a primary outcome, conditional on the adjudicated reference. For eligible, M1, and joint totals, we added the weighted human-minus-fixed-model residuals in audited registrations to the locked model census count. Each registration was a sampling cluster. The primary ratio used the corrected joint and M1 totals.

The plan specified a stratified without-replacement variance with finite population correction and linearization for ratios, with hypergeometric inversion for sparse strata. A formal unit-level interval requires a validated bound on units per registration, which was not available. We report the registered NCT-level compatible range and separate unknown-assignment scenarios.

We estimated weighted sensitivity, positive predictive value (PPV), and accuracy for M1, E1a, and their intersection. Under the registered claim rule, a model could be described as meeting the standard only if the lower limit of the design-compatible 2-sided 95% interval for sensitivity or PPV was at least 70%; this rule applies to the first wave only. Reference-unknown units were reported separately from known negatives. Prespecified sensitivity analyses addressed same-version conflict and first posting by study start.

For the post hoc audit, counts in the fully audited model-flagged registrations are finite counts without sampling variance. Unknown-assignment scenarios allowed only evidence-compatible assignments within documented, source-supported unit rosters. An exploratory full-frame estimate conditioned on the first-wave roster and adjudication and corrected the model census in strata 3 and 4 with the new samples. Its NCT-level compatible range inverted the hypergeometric lower tail in each stratum at 1-sided α = .025. Two descriptions added outside the registered extension are labeled as such.

## Results

### Preregistered main estimate

The main frame contained 1850 unique registrations. The probability sample comprised 140 main-frame registrations and 10 disease-only registrations (Figure 1). In the main-frame sample, 71 units met eligibility and pathway criteria. Ten were confirmed M1, and 3 of those 10 had an E1a primary outcome.

**Figure 1.**
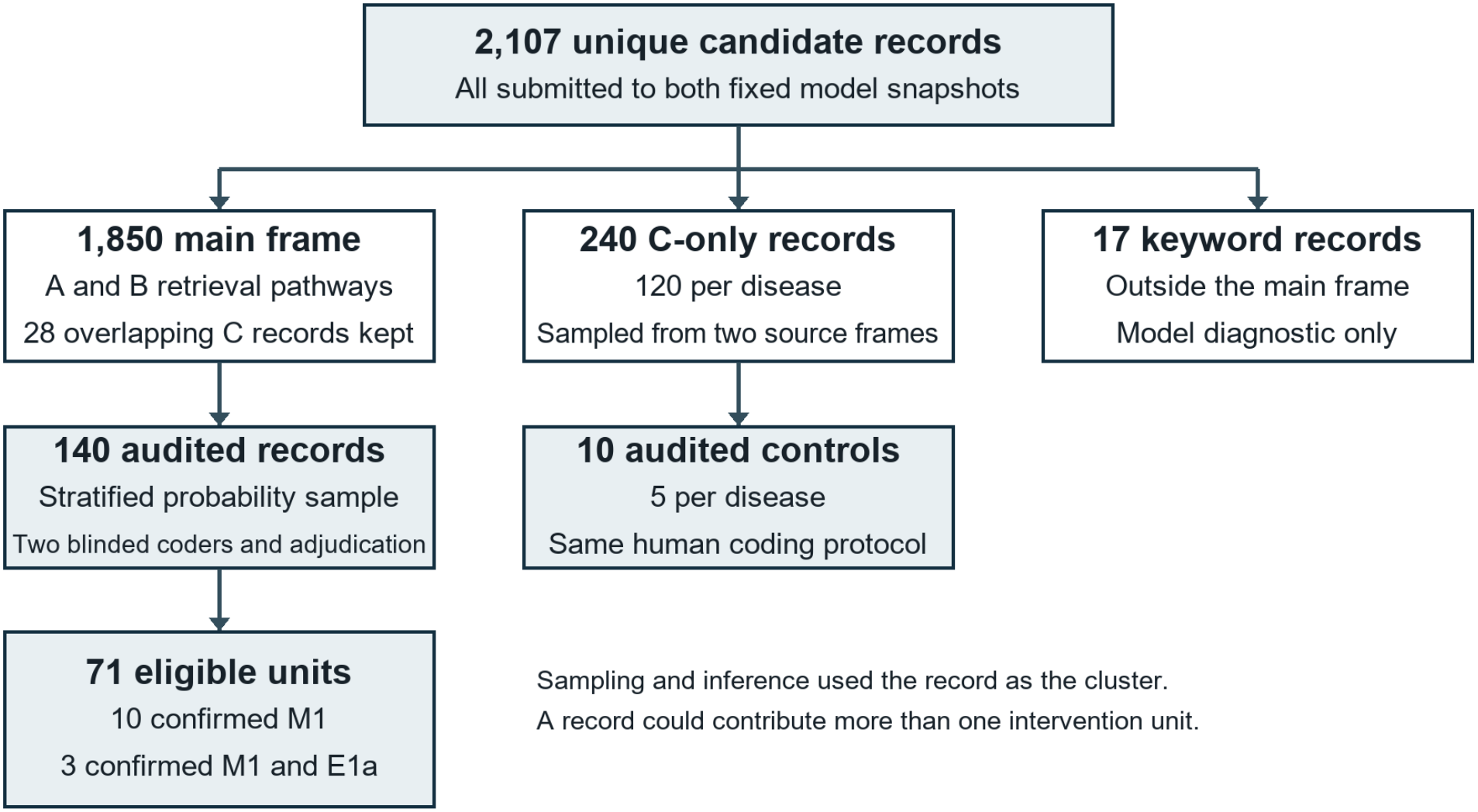
Registry Candidate Frame and First-Wave Probability Verification. A trial registration was the sampling cluster. The first-stage disease-only draws served as the conditional diagnostic frames. The 28 disease-pathway records found by a main pathway were included once in the main frame.

The fixed census contributed 487 eligible, 30 M1, and no joint automatic-positive units. Adding the weighted residuals yielded corrected estimates of 798.70 eligible, 33.03 M1, and 7.72 joint units. The preregistered ratio was 23.4%. The NCT-level 95% compatible range was 0.58% to 100%. A formal unit-level interval could not be established.

Neither human agreement gate passed. Across 139 matched, jointly included units, raw agreement was 100 of 139 (71.9%; κ = 0.407) for mechanism and 75 of 139 (54.0%; κ = 0.435) for outcome. Merging the 3 single-disease categories yielded agreement in 124 of 139 (89.2%; κ = 0.766).

### Prespecified model verification and sensitivity analyses

The fixed rule had no E1a automatic positives among the 1850 main-frame registrations and detected none of the 6 E1a units in the adjudicated sample. It produced at least 1 DEFER in 1075 registrations. Model A detected 3 of 6 and model B detected 1 of 6 (weighted sensitivities, 28.0% and 9.3%) (Table 1). Both models missed 2 E1a units, which were also 2 of the 3 joint positives. For M1, the models detected 9 and 7 of 10 units, and the fixed rule detected 6. No E1a sensitivity estimate met the 70% claim rule.

**Table 1.** Model Classification Against the Adjudicated Reference in the Preregistered Audit.

| **Target** | **Encoder** | **Reference positives detected** | **Weighted sensitivity** | **Known reference PPV count** | **Weighted PPV** | **Weighted accuracy** |
|---|---|---|---|---|---|---|
| M1 | A | 9/10 | 89.1% | 9/14 | 68.2% | 97.4% |
| M1 | B | 7/10 | 67.4% | 7/12 | 62.1% | 96.4% |
| M1 | Fixed rule | 6/10 | 56.5% | 6/10 | 64.8% | 96.4% |
| E1a | A | 3/6 | 28.0% | 3/3 | 100.0% | 99.0% |
| E1a | B | 1/6 | 9.3% | 1/1 | 100.0% | 98.8% |
| E1a | Fixed rule | 0/6 | 0.0% | 0/0 | Not estimable | 98.6% |
| M1 and E1a | A | 1/3 | 12.9% | 1/1 | 100.0% | 99.1% |
| M1 and E1a | B | 0/3 | 0.0% | 0/0 | Not estimable | 99.0% |
| M1 and E1a | Fixed rule | 0/3 | 0.0% | 0/0 | Not estimable | 99.0% |

PPV indicates positive predictive value. The unweighted accuracy denominators were 62, 75, and 72 units for M1, E1a, and their intersection. Weighted denominators were 645.77, 789.37, and 786.37. All estimates use the original verification strata. eTable 2 gives numerator and denominator values and the corresponding formal or conditional intervals. The fixed rule had no confirmed E1a or joint automatic positives. The main analysis used eligible or candidate aligned units. The table covers the first wave.

Model A nominated 4 E1a automatic-positive units; 3 had a positive reference and 1 had an unknown reference (unweighted PPV of 75% or 100%, depending on how the unknown reference is assigned). Model B’s sole automatic E1a positive had a positive reference. PPV for the fixed rule was not estimable for E1a or the joint outcome. Performance details and audit denominators are given in eTable 2 in the Supplement.

All 1850 main-frame records had a usable first version. Restriction to the 927 records first posted no later than the start date yielded 28.6%. The same-version-conflict sensitivity analysis remained 23.4%. Assigning unresolved classifications within the auditable roster produced a range from 3.48% to 29.76%. In the disease-only groups, 1 confirmed E1a unit was detected by neither model.

### Post hoc audit of the model-enriched subframe

All 76 extension registrations were coded and adjudicated, and each had a usable first version. Before adjudication, the coders agreed on trial eligibility in 76 of 76 registrations, on mechanism in 76 of 82 matched units (92.7%; κ = 0.875), and on outcome in 71 of 82 (86.6%; κ = 0.838). In the 56 newly audited model-flagged registrations, the values were 56 of 62 (90.3%; κ = 0.811) and 51 of 62 (82.3%; κ = 0.783). Unit rosters matched completely in 36 of 76 registrations; the other 40 required roster review, which included 2 substantive roster disputes.

Counts by wave are shown in Table 2. In the extension, 29 of 48 eligible units in the model-flagged registrations were confirmed M1, and 3 of the 29 (10.3%) had an E1a primary outcome. Across both waves, the 86 model-flagged registrations contained 69 eligible units, 39 confirmed M1 units, and 6 M1 units with an E1a primary outcome (15.4%). At the registration level, 6 of 33 registrations with a confirmed M1 unit (18.2%) had such a unit. Under evidence-compatible assignments of unknown classifications within documented rosters, the unit proportion ranged from 12.5% to 21.4% and the registration proportion from 15.4% to 25.0%. One registration had an unresolved roster, and these ranges do not extend to units outside documented rosters. These totals combine 2 coding procedures.

**Table 2.** Confirmed Aging-Mechanism Units and Cross-Disease Primary Outcomes by Stratum and Wave.

| **Stratum and wave** | **Registrations audited, No.** | **Eligible units, No.** | **M1 units, No.** | **M1 units with E1a, No. (%)** | **Registrations with M1 unit, No.** | **Registrations with M1 and E1a unit, No. (%)** |
|---|---|---|---|---|---|---|
| Stratum 1, first wave | 5 | 4 | 1 | 1 (100) | 1 | 1 (100) |
| Stratum 2, first wave | 25 | 17 | 9 | 2 (22.2) | 8 | 2 (25.0) |
| Stratum 2, extension | 56 | 48 | 29 | 3 (10.3) | 24 | 3 (12.5) |
| Stratum 2, both waves | 81 | 65 | 38 | 5 (13.2) | 32 | 5 (15.6) |
| Strata 1 and 2, both waves | 86 | 69 | 39 | 6 (15.4) | 33 | 6 (18.2) |
| Stratum 3 sample, first wave | 30 | 8 | 0 | 0 (NE) | 0 | 0 (NE) |
| Stratum 4 sample, first wave | 80 | 42 | 0 | 0 (NE) | 0 | 0 (NE) |
| Stratum 3 sample, extension | 11 | 2 | 0 | 0 (NE) | 0 | 0 (NE) |
| Stratum 4 sample, extension | 9 | 5 | 0 | 0 (NE) | 0 | 0 (NE) |

M1 indicates a confirmed aging-mechanism intervention–trial unit; E1a, a cross-disease clinical primary outcome; NE, proportion not estimable. Stratum 1 contains registrations in which model output indicated both M1 and E1a for a candidate unit; stratum 2, other registrations in which either model indicated a possible M1 unit; stratum 3, remaining registrations with other uncertainty signals (eg, same-version conflict, unknown mechanism, E1a only, or insufficient first version or model response); stratum 4, the rest. Percentages use confirmed M1 units, or registrations with a confirmed M1 unit, as the denominator. Rows that combine waves combine 2 coding procedures (see Methods). Extension rows and combined rows are post hoc.

The 20 registrations sampled from strata 3 and 4 contained 7 eligible units and no confirmed M1 unit. The exploratory conditional full-frame estimate, a mixed-procedure estimate, therefore equaled the audited counts (39 M1 and 6 joint units; 15.4%). The diagnostic variance of the M1 total, the joint total, and their ratio was zero and is not a measure of precision. The NCT-level 95% compatible range was 1.1% to 94.9%, because up to 498 unaudited registrations could contain a confirmed M1 unit. A formal unit-level interval could not be established.

In the model-flagged registrations, the fixed rule automatically identified 20 of the 39 confirmed M1 units and none of the 6 with a human-confirmed E1a primary outcome (4 not detected and 2 indeterminate under the fixed rule).

In descriptions added outside the registered extension, the primary outcomes of the 39 confirmed M1 units were cross-disease clinical (6), single disease (10), safety, pharmacokinetic, or target engagement (7), other (14), and unknown (2). Of the 193 trials in the recent review,^3^ 24 were in our frame, including 4 of the 7 that it classified as directly targeting aging. Of the other 3, 1 was first posted after our window, 1 was recorded as a combination-product intervention in the frozen registry evidence, and 1 could not be explained.

## Discussion

In the audited model-flagged registrations, a minority of intervention strategies confirmed as testing aging mechanisms had a cross-disease clinical primary outcome. The preregistered estimate was 23.4%, but it rested on 10 units, a wide compatible range, and human agreement below the prespecified gates. After the post hoc extension, 6 of 39 units across both waves (15.4%) had such an outcome. The 2 results came from different coding procedures and should be read separately. Neither supports a precise estimate for registrations the models did not flag.

These findings complement a recent pipeline review that classified ongoing trials by population and hallmark and concluded that most aim to treat age-related diseases.^3^ Our frame covered a decade of first registrations, including completed trials, and 24 of that review’s 193 trials were in it. Classifying the registered primary outcome adds a separate observation: among units judged to test an aging mechanism, most primary outcomes concerned a single disease, pharmacology, or other measures. A primary outcome can have clinical value without meeting the study definition, and this study did not assess efficacy, trial quality, or whether investigators should have selected another outcome.

The individual snapshots recognized some cross-disease outcomes, while the fixed combination rule automatically detected none in either wave. A positive entered the fixed output only when both snapshots gave a compatible positive label for an aligned strategy. When a rare category is recognized by 1 snapshot only, requiring agreement removes the signal. The study did not compare alternative ensembles.

The probability audit made it possible to find reference positives among records without an automatic positive. A validation set restricted to automatic positives could not have estimated jointly missed outcomes.

## Limitations

First, neither full human coding axis met the prespecified gate in the first wave, and the adjudicated reference may retain classification error. Second, the extension was post hoc. It was planned after the first-wave results were known, the coders knew those results, and coding procedures differed between waves. Outcome agreement in the newly audited model-flagged registrations (82.3%) was below the 85% value used for the first-wave gate. Third, few registrations outside the model-flagged strata were audited (130 of 1764 across both waves), so uncertainty for the full frame remains wide. Fourth, the candidate lists and legal-entity sources limit what the frame covers. Some trials in a recent review were outside the frame.^3^

Fifth, the same provider supplied both models, and their errors may correlate. Sixth, the physician used machine translation for reading and AI language polishing of free-text reasons in the first wave, which could affect how evidence was interpreted even with independent classification and manual adjudication. Last, the supplemental and unregistered descriptions were specified after results were known and are sensitive to small cells and unknown assignments.

## Conclusions

In this candidate frame, the preregistered estimate of confirmed aging-mechanism units with a cross-disease clinical primary outcome was 23.4%, with substantial uncertainty and human agreement below the prespecified thresholds. After a post hoc extension completed the audit of the model-flagged registrations, 6 of 39 confirmed units across both waves (15.4%) had such an outcome. The fixed rule requiring agreement between the 2 model snapshots automatically detected none of the verified positives. Expert verification remains necessary for this workflow.

## Data Availability

All source trial registration records are publicly available from ClinicalTrials.gov (https://clinicaltrials.gov). The study preregistration and post hoc extension protocol are publicly available on OSF (https://osf.io/vpfmh and https://osf.io/k8qdp). Aggregate results are reported in the manuscript and Supplement. Analysis code and aggregate derived data are available from the corresponding authors upon reasonable request.

https://osf.io/vpfmh

https://osf.io/k8qdp

## Article Information

### Author Contributions

Drs Xu and Li had full access to all of the data in the study and take responsibility for the integrity of the data and the accuracy of the data analysis. Drs Xu and Li contributed equally as co–first authors. Concept and design: Xu. Acquisition, analysis, or interpretation of data: Xu, Li. Drafting of the manuscript: Xu, Li. Critical review of the manuscript for important intellectual content: Xu, Li. Statistical analysis: Xu, Li.

### Data Sharing Statement

ClinicalTrials.gov provides the public source records. The preregistration (OSF vpfmh) and the post hoc extension protocol (OSF k8qdp) are publicly available on OSF (https://osf.io/vpfmh and https://osf.io/k8qdp), with the frozen protocols, statistical plans, and file hashes. The Supplement reports aggregate results. Analysis code and aggregate derived data are available from the corresponding authors on reasonable request.

### Additional Information

OpenAI Codex (OpenAI; GPT-6 series models) was used in November and December 2026 to write and check analysis and audit code, to draft and edit manuscript text and the Supplement, and to produce the diagram and tables. Claude (Anthropic; Claude Fable 5.2) was used in the same period to help plan the workflow and to revise the manuscript text. The 2 OpenAI model snapshots evaluated in the study, and the physician coder’s use of reading translation and AI polishing of free-text reasons in the first wave, are described in the Methods. The authors reviewed and verified all content and take responsibility for it.

