## Supplemental File for "Cross-Disease Primary Outcomes in Geroscience Drug Trials and Validation of Language Models"

### Supplemental Methods and Results

Supplemental Online Content. Xu B, Li J. Cross-disease primary outcomes in geroscience drug trials and validation of language models.

Cross Disease Primary Outcomes in Geroscience Drug Trials and Validation of Language Models

Includes eMethods, eResults, detailed denominators, reporting checklists, and the deviations and exposure timeline.

#### eMethods

##### Registration and provenance

The active frozen documents were approved before formal coding. OSF vpfmh was registered on November 20, 2026 at 16:34 Pacific time (November 21 at 00:34 UTC), initially under embargo; the embargo was lifted on December 5, 2026. The local three-file registration upload, 31 hashed ZIP entries plus the inner checksum list, statistical plan and signed execution lock were verified. Anonymous access could not confirm the embargoed record. The editable manuscript package includes a byte-identical local copy of the three submitted files for editorial review.

##### Registry inputs

The frozen discovery frame used ClinicalTrials.gov API 2.0.5 and the November 18, 2026 registry snapshot. Eligibility used the first posted date from 2016 through 2025. The pipeline checked the first history version against the registry number, posting date and source fields. It preserved structured primary, secondary and other outcomes, arm and intervention ordering and masked study materials. Current records helped discover candidates and supported design or mechanism evidence when needed. Current-version primary outcomes were kept out of first-version E1a. Prompts, route dictionaries, masked source fields and the manual are available in the frozen files.

##### Unit identity

The frozen rules use the same registered experimental strategy, normalized active components, source arms and interventions, and any validated frozen aliases. Comparisons are based on unique registered bundles. Ambiguous one-to-many relationships remain unmatched. The audit recorded 189 manual drug units across 150 registrations before a separate pathway audit. That controller classified 74 in-path, 99 out-of-path and 16 unresolved. It did not change the locked human mechanism or endpoint codes.

##### Research use of AI

OpenAI gpt-5.4-2026-03-05 and gpt-5.2-2025-12-11 coded the same evidence between the logged first and last production attempts on November 21, 2026 (UTC). Model snapshots were used as supplied without study training or fine-tuning. Provider training dates, training text and overlap are undisclosed. The intended users were retrospective registry researchers. One registry record was sent per stateless Responses API request using the same system and user template, strict JSON schema, temperature 0, top-p 1, no reasoning effort, no tools, storage off and a maximum of 14,000 output tokens. A generation seed was not exposed. Both streams received identical original prompt semantics throughout. No clinical deployment or patient decision-making was evaluated.

#### Operations and invalid responses

The effective locked formal streams comprised 2,112 attempts for A and 2,124 for B, with 2,106 and 2,100 valid terminal completions, respectively. A retained one local field-rule failure without a repair prompt. B retained seven incomplete terminal responses. Connection failures and invalid response treatment were documented in append-only records, including a separate investigator-approved recovery round after exhausted network attempts. The original payloads were reused. Twelve invalid responses were recorded across B attempts (11 incomplete and one local-rule violation). A had one invalid attempt. Costs derived from usage including preflight were US $72.08 and $61.91 for A and B. These values do not include taxes or unobserved charges.

#### Human reference

The two coders reviewed study design, experimental interventions, mechanism and all applicable primary outcomes using v1.1, after calibration outside the formal coding exercise. One was a study investigator and the other was a physician. Dates, source evidence and original judgments were retained. The physician used machine translation as a Chinese reading aid and AI language polishing on free-text reasons. Classification decisions were made independently. The complete clinician export was verified against its source and the retained draft provenance. Joint discussion and written adjudication were performed without AI suggestions or polishing. The investigator holds a PhD in genetics, and the physician is an ophthalmologist (MD, PhD). Tool names and versions were not recorded.

#### Probability weights and sparse inference

Each main-frame cell was defined by risk priority and acquisition pathway. Nonempty cells started at min(2, N), with additional places allocated by Hamilton largest remainders after risk priorities and capacity adjustments. The realized audit was drawn with one stratified no-replacement Fisher–Yates pass based on unbiased bounded integers and locked membership. Records from strata audited completely have zero design variance. Domain analyses use the original design with zero contributions outside the domain. Exact intervals invert the hypergeometric tails for each relevant NCT count or supported cluster count threshold and split the error budget over the applicable contrasts, strata and levels. The provisional number-of-units cap is max(1, A rows + I rows). Negative residuals use the known model census count as support. Failing to validate a human unit ceiling prevents the assumption-based upper bound from serving as a formal unit interval.

#### Post hoc supplement

The dated supplementary plan was written after the full first-round aggregate output and review were known. It lists every planned table and its denominator. The post hoc paired-ratio diagnostic variance retains all 140 audited NCTs. The cross-classification of mechanism family and outcome was screened for cells with fewer than three units or fewer than three distinct NCTs. Where pooling could still reveal rare cells by subtraction, the two-way display was suppressed and both one-way margins were reported. Zero counts are displayed. Missing reference and zero positive-prediction denominators are separate states.

### Post hoc audit of the model-enriched subframe

#### Extension sampling and scope

After the first-wave results were known, a separately registered post hoc extension (OSF k8qdp, linked in its title and description to vpfmh) audited all 56 remaining S2 registrations with conditional inclusion probability 1. Random samples of 11 of 1,047 remaining S3 registrations and 9 of 607 remaining S4 registrations were drawn separately and interleaved with S2. Each draw used equal probabilities without replacement over the full residual risk stratum. The conditional inclusion probabilities were 11/1047 and 9/607. Original retrieval paths were retained for descriptive breakdowns after lock.

The custodian replayed the logged partial Fisher–Yates selection against the frozen roster. There was zero first-wave overlap. The original audited records and adjudications were carried forward, and the disease-only controls and the out-of-frame keyword records were outside the extension. The preregistered conditional expansion was declined after the trigger and independent review. The targeted extension used the previously frozen predictions with zero new model API requests. No selected record was replaced.

#### Masking, independent locks, and adjudication

A noncoding custodian prepared separate offline packages for the investigator and physician. Both received the same frozen first-public-version evidence in uniform packages, with role-specific pseudonyms and independently randomized, interleaved order. Original identifiers, retrieval and risk assignments, model outputs, previous answers, and the other coder’s judgments were withheld. Source details required for classification were retained. Package, order, and metadata checks addressed explicit leakage, while source clues and the investigator’s knowledge of allocation could limit masking.

Both coders used the frozen v1.1 manual, the two standalone frozen references and a v1.1-equivalent decision aid. They independently documented scope, strategy identity and source arm/intervention links, mechanism, applicability of structured first-version primary outcomes, E1a, E category and same-version conflict. Forms included possible recognition and evidence-gap or masking flags. Original exports were verified and separately locked with hashes and UTC times before comparison.

In stages 1–2 the coders resolved trial scope and the unit roster with source arm and intervention evidence, then locked that stage. At stages 3–6 they reconsidered mechanism, endpoint applicability, E1a, E category and same-version conflict on the settled roster, retaining the two initial ratings, evidence-backed joint rulings and unresolved unknowns. The common adjudication and frozen independent IN/OUT/UNKNOWN pathway review preceded the post-lock joins. Pairing required unique source-supported matches under the frozen arm/intervention and alias rules. Uncertain links remained unlinked. The reference retained all original wave-specific rulings.

#### Differences in procedure and prior exposure

In both waves the coders used the frozen first public registry version, manual, category thresholds and source-based linkage and pathway rules. For the first wave, the manual referred to the Chang 92-cause panel and the reviewed MeSH crosswalk. Neither standalone file accompanied the independent packages or was separately sent during independent coding. The files were shared after the independent locks at the November 23, 2026, 00:19 UTC handoff (reported to the minute) and first used for judgments in stages 3–6. Hash-matched copies were supplied to both coders at the start of extension independent coding.

The reference files inform the single-disease subtype distinctions. Available aggregate records leave open effects on linkage, applicability, eligibility or the joint classification. The extension included a locked E1a reconsideration from stage 5 based on the structured first-version endpoint and trial purpose. Its cause was not attributed to the reference files. Wave-specific results therefore take priority. Combined counts and the exploratory conditional frame estimate reflect mixed procedures. The full-axis agreement gate and the prespecified performance claim rule apply to first-wave validation. Extension agreement is descriptive.

Both coders had first-wave calibration and adjudication experience and knew the first-wave aggregate results. The investigator knew the extension allocation. The delivery attestation recorded no disclosure of the specific allocation to the physician. There was no documented case-level model-label disclosure before the locks.

| Coder | No recognition flagged, first wave / extension | Extension evidence gap, yes / no | First-wave language tools | Extension language tools |
| --- | --- | --- | --- | --- |
| Researcher | 150 / 76 | 39 / 37 | Actual use undocumented in available records. | None, by author report. Not independently verifiable from logs. |
| Physician | 150 / 76 | 33 / 43 | Reading translation into Chinese and AI polishing of free-text reasons. Classification was independent. Versions and item-level scope unverified. | None, by author report. Not independently verifiable from logs. |

The extension plan allowed logged reading-only translation, with the original source controlling classification. It prohibited AI suggestions and language polishing in coding and adjudication. The investigator attested to no use of AI classification suggestions. The authors report that neither coder used translation or AI tools in the extension. The available aggregate evidence cannot establish actual reading translation exposure or independently verify the absence of extension free-text polishing.

#### Registration timing deviation

The downloaded k8qdp plan matched the frozen local plan byte for byte (SHA-256 b6fbdc944731ea0a11822a517047814080917acc647d6c094bc036b6f0c6b634). The saved anonymous OSF API response returned HTTP 401 without a creation, submission, registration, approval or embargo-end timestamp. The researcher attestation was logged on November 26, 2026 at 08:41:05.908 UTC, before the draw started at 08:41:22.669 UTC. The attestation reported November 26, 2026, 12:32 AM Pacific time. Direct independent confirmation of the OSF registration timestamp was unavailable. The audit proceeded with the recorded timing deviation and the locked data.

The available OSF Metadata PDF shows the extension title and parent link. The Overview PDF shows an embargoed registration. The requested Date Created screenshot was unavailable in the specified download locations. The reported minute reading has no verified page time zone, and a creation display alone cannot establish the registration or approval time. Details are retained in the study verification records. After both embargoes were lifted on December 5, 2026, the public OSF pages displayed Date Registered as November 20, 2026, 4:34 PM for vpfmh and November 26, 2026, 12:32 AM for k8qdp (Pacific time as displayed to the investigator).

##### Conditional summaries and uncertainty

The fully audited S1/S2 subframe is a finite count under the adjudication regimes used. For each documented source-supported candidate, unknown assignments obey eligible ≥ M1 ≥ joint within its registration and constraints on unit identity and endpoint applicability. Ratios use positive feasible denominators. The lower-priority audits show new observations separately. The conditional full-frame estimate adds the locked human contribution from the fully audited model-enriched subframe and first-wave S3/S4 audits to each residual stratum’s fixed census total plus the probability-weighted human-minus-fixed difference. Registrations are the sampling clusters. The variance uses within-stratum residuals and finite population correction. The ratio uses paired residual linearization.

Sparse linearization is diagnostic. The NCT-level compatible range uses lower-tail hypergeometric inversion in the two residual strata with one-sided alpha .025 each and a simultaneous Bonferroni allocation. It is conditional on the recorded confirmed classifications. The separate unknown-assignment scenarios do not assign an undocumented roster size, and a formal unit-level interval needs verified finite support.

#### eResults

**eTable 1. Main Frame, Design Corrections, and Prespecified Sensitivity Estimates**

| Target | Human units | Fixed units in sample | Fixed census | Weighted residual | Corrected units | NCT 95% range |
| --- | --- | --- | --- | --- | --- | --- |
| Eligible | 71 | 57 | 487 | 311.7 | 798.7 | 281 to 1,248 |
| M1 | 10 | 11 | 30 | 3.03 | 33.03 | 10 to 517 |
| M1 and E1a | 3 | 0 | 0 | 7.72 | 7.72 | 3 to 497 |

Main-frame denominator 1850 registrations, audit 140. Point ratio 23.38%. NCT compatible range 0.58% to 100%. The unit-cap scenario is 0.03% to 100%. No formal unit-level interval was established. The NCT ranges above are simultaneous under the frozen hypergeometric procedure.

**Main A∪B** 1850 frame NCTs and 140 audited. Corrected joint and M1 7.72/33.03. Point 23.38%. NCT 95% range 0.58% to 100.00%. Unit-cap range 0.03% to 100.00%. Unknown assignment 3.48% to 29.76%.

**Conflict sensitivity** 1850 frame NCTs and 140 audited. Corrected joint and M1 7.72/33.03. Point 23.38%. NCT 95% range 0.58% to 100.00%. Unit-cap range 0.03% to 100.00%. Unknown assignment 3.48% to 29.76%.

**Posted no later than start** 927 frame NCTs and 68 audited. Corrected joint and M1 7.72/27.03. Point 28.58%. NCT 95% range 0.59% to 100.00%. Unit-cap range 0.06% to 100.00%. Unknown assignment 5.36% to 33.50%.

**A-only pathway** 1818 frame NCTs and 133 audited. Corrected joint and M1 7.72/34.03. Point 22.70%. NCT 95% range 0.64% to 100.00%. Unit-cap range 0.03% to 100.00%. Unknown assignment 4.18% to 28.96%.

All 1850 main-frame records had a usable first version. First posting preceded or equaled the study start for 927, followed it for 718, and was ambiguous because of date precision for 205. The corresponding audited counts were 68, 48 and 24.

| Risk and path | Frame NCTs | Audited NCTs | Conditional inclusion probability |
| --- | --- | --- | --- |
| S1/A_common_only | 2 | 2 | 2/2 (100.00%) |
| S1/A_focus_no_B | 3 | 3 | 3/3 (100.00%) |
| S2/A_common_only | 23 | 7 | 7/23 (30.43%) |
| S2/A_focus_no_B | 55 | 16 | 16/55 (29.09%) |
| S2/B | 3 | 2 | 2/3 (66.67%) |
| S3/A_common_only | 920 | 23 | 23/920 (2.50%) |
| S3/A_focus_no_B | 138 | 5 | 5/138 (3.62%) |
| S3/B | 19 | 2 | 2/19 (10.53%) |
| S4/A_common_only | 573 | 64 | 64/573 (11.17%) |
| S4/A_focus_no_B | 104 | 13 | 13/104 (12.50%) |
| S4/B | 10 | 3 | 3/10 (30.00%) |
| C_only_knee/C_only_knee | 120 | 5 | 5/120 (4.17%) |
| C_only_AD/C_only_AD | 120 | 5 | 5/120 (4.17%) |

S1 exhausted at 5 and the locked redistribution produced 25 S2, 30 S3 and 80 S4 places. Five records with fixed calibration flags were present in the active main frame, and two were audited. They remain in the prespecified frame analysis and are omitted with all previous pilot records in the never-seen sensitivity.

#### eTable 1 Continued. Independent Human Agreement Before Adjudication

| Matching | Axis | Raw | Cohen κ | AC1 full | AC1 seen | PABAK K | PABAK 2Po−1 |
| --- | --- | --- | --- | --- | --- | --- | --- |
| prior | case_eligibility | 143/150 | 0.2 | 0.95 | 0.95 | 0.93 | 0.91 |
| prior | M | 101/138 | 0.42 | 0.69 | 0.66 | 0.64 | 0.46 |
| prior | E | 73/138 | 0.42 | 0.47 | 0.44 | 0.46 | 0.06 |
| primary | case_eligibility | 143/150 | 0.2 | 0.95 | 0.95 | 0.93 | 0.91 |
| primary | M | 100/139 | 0.41 | 0.67 | 0.64 | 0.63 | 0.44 |
| primary | E | 75/139 | 0.44 | 0.48 | 0.46 | 0.47 | 0.08 |

#### Verified agreement matrix for case_eligibility

| Researcher row | 纳入 | 排除 | 未知 |
| --- | --- | --- | --- |
| 纳入 | 142 | 4 | 0 |
| 排除 | 3 | 1 | 0 |
| 未知 | 0 | 0 | 0 |

#### Verified agreement matrix for M

| Researcher row | M1 | M2 | M_NONE | M_UNKNOWN |
| --- | --- | --- | --- | --- |
| M1 | 8 | 2 | 0 | 2 |
| M2 | 0 | 80 | 0 | 1 |
| M_NONE | 0 | 0 | 0 | 0 |
| M_UNKNOWN | 0 | 34 | 0 | 12 |

##### Verified agreement matrix for E

| Researcher row | E1a | E1b | E2 | E3 | E_SINGLE_UNMAPPED | E_SPK | E_OTHER | E_UNKNOWN |
| --- | --- | --- | --- | --- | --- | --- | --- | --- |
| E1a | 4 | 0 | 0 | 0 | 0 | 0 | 0 | 0 |
| E1b | 0 | 0 | 0 | 0 | 0 | 0 | 0 | 0 |
| E2 | 0 | 0 | 27 | 0 | 0 | 0 | 0 | 0 |
| E3 | 0 | 0 | 30 | 3 | 7 | 0 | 0 | 0 |
| E_SINGLE_UNMAPPED | 0 | 0 | 12 | 0 | 13 | 0 | 0 | 0 |
| E_SPK | 0 | 0 | 1 | 0 | 0 | 23 | 2 | 0 |
| E_OTHER | 0 | 0 | 10 | 0 | 2 | 0 | 5 | 0 |
| E_UNKNOWN | 0 | 0 | 0 | 0 | 0 | 0 | 0 | 0 |

##### Verified agreement matrix for E1a

| Researcher row | 是 | 否 | 未知 |
| --- | --- | --- | --- |
| 是 | 4 | 0 | 0 |
| 否 | 0 | 135 | 0 |
| 未知 | 0 | 0 | 0 |

On the revised pairing, M and E gates were 100/139 and 75/139, respectively. The prespecified single-disease collapsed E sensitivity was 124/139, κ 0.766. Including unmatched eligible units as disagreements gave M 100/250 and E 75/250. Earlier post hoc human summaries are archived separately: M1 versus other κ 0.785 after pairing correction, and E1a three-category agreement 139/139.

#### eTable 2. Prespecified Performance and Audit Denominators

Each metric row gives observed and weighted numerator and denominator. Ranges marked conditional use the provisional registry-derived unit cap. NCT ranges refer to the binary trial target. PPV with zero automatic positives across the census has no denominator. For PPV, the two simultaneous exact count bounds and the locked all-positive count also yield the range after possible assignment of all unresolved automatic positives.

##### A∪B candidate union

| Encoder target | Metric | Raw and weighted | Estimate | Formal unit 95% | Conditional unit 95% | NCT count and 95% | PPV all positives |
| --- | --- | --- | --- | --- | --- | --- | --- |
| A M1 | Accuracy | 56/62<br>629.18/645.77 | 97.4% | Not established | 0.89% to 99.97% | 50/56<br>27.46% to 99.36% | — |
| A M1 | Sensitivity | 9/10<br>28.2/31.63 | 89.1% | Not established | 0.05% to 99.19% | 8/9<br>1.88% to 99.80% | — |
| A M1 | PPV | 9/14<br>28.2/41.36 | 68.2% | 10.42% to 95.37% | Not established | 8/13<br>1.83% to 99.00% | 18.18% to 90.91% |
| A E1a | Accuracy | 72/75<br>781.64/789.37 | 99.0% | Not established | 1.24% to 99.98% | 60/62<br>31.75% to 99.79% | — |
| A E1a | Sensitivity | 3/6<br>3/10.72 | 28.0% | Not established | 0.02% to 50.00% | 4/6<br>0.84% to 99.58% | — |

| Encoder target | Metric | Raw and weighted | Estimate | Formal unit 95% | Conditional unit 95% | NCT count and 95% | PPV all positives |
| --- | --- | --- | --- | --- | --- | --- | --- |
| A E1a | PPV | 3/3<br>3/3 | 100.0% | 100.00% to 100.00% | Not established | 4/4<br>0.85% to 100.00% | 75.00% to 100.00% |
| A M1 and E1a | Accuracy | 70/72<br>779.64/786.37 | 99.1% | Not established | 1.23% to 99.99% | 57/59<br>31.46% to 99.79% | — |
| A M1 and E1a | Sensitivity | 1/3<br>1/7.72 | 12.9% | Not established | 0.01% to 33.33% | 1/3<br>0.21% to 99.57% | — |
| A M1 and E1a | PPV | 1/1<br>1/1 | 100.0% | 100.00% to 100.00% | Not established | 1/1<br>0.21% to 100.00% | 25.00% to 100.00% |
| B M1 | Accuracy | 54/62<br>622.45/645.77 | 96.4% | Not established | 0.88% to 99.96% | 50/56<br>27.54% to 99.36% | — |
| B M1 | Sensitivity | 7/10<br>21.32/31.63 | 67.4% | Not established | 0.04% to 96.15% | 8/9<br>1.88% to 99.80% | — |
| B M1 | PPV | 7/12<br>21.32/34.33 | 62.1% | 11.67% to 92.75% | Not established | 8/13<br>1.84% to 99.00% | 17.95% to 87.18% |
| B E1a | Accuracy | 70/75<br>779.64/789.37 | 98.8% | Not established | 1.23% to 99.97% | 57/62<br>31.32% to 99.49% | — |
| B E1a | Sensitivity | 1/6<br>1/10.72 | 9.3% | Not established | 0.01% to 16.67% | 1/6<br>0.21% to 98.94% | — |
| B E1a | PPV | 1/1<br>1/1 | 100.0% | 100.00% to 100.00% | Not established | 1/1<br>0.21% to 100.00% | 100.00% to 100.00% |
| B M1 and E1a | Accuracy | 69/72<br>778.64/786.37 | 99.0% | Not established | 1.22% to 99.98% | 56/59<br>31.31% to 99.69% | — |
| B M1 and E1a | Sensitivity | 0/3<br>0/7.72 | 0.0% | 0.00% to 0.00% | 0.00% to 0.00% | 0/3<br>0.00% to 99.36% | — |
| B M1 and E1a | PPV | 0/0<br>0/0 | Not estimable | Not established | Not established | 0/0<br>0.00% to 100.00% | — |
| Fixed rule M1 | Accuracy | 54/62<br>622.3/645.77 | 96.4% | Not established | 0.88% to 99.96% | 49/56<br>27.12% to 99.25% | — |
| Fixed rule M1 | Sensitivity | 6/10<br>17.88/31.63 | 56.5% | Not established | 0.03% to 94.74% | 6/9<br>1.23% to 99.39% | — |
| Fixed rule M1 | PPV | 6/10<br>17.88/27.61 | 64.8% | 10.71% to 93.75% | Not established | 6/10<br>1.24% to 99.19% | 20.00% to 86.67% |
| Fixed rule E1a | Accuracy | 69/75<br>778.64/789.37 | 98.6% | Not established | 1.22% to 99.97% | 56/62<br>31.18% to 99.38% | — |
| Fixed rule E1a | Sensitivity | 0/6<br>0/10.72 | 0.0% | 0.00% to 0.00% | 0.00% to 0.00% | 0/6<br>0.00% to 98.73% | — |
| Fixed rule E1a | PPV | 0/0<br>0/0 | Not estimable | Not established | Not established | 0/0<br>0.00% to 100.00% | — |
| Fixed rule M1 and E1a | Accuracy | 69/72<br>778.64/786.37 | 99.0% | Not established | 1.22% to 99.98% | 56/59<br>31.31% to 99.69% | — |

| Encoder target | Metric | Raw and weighted | Estimate | Formal unit 95% | Conditional unit 95% | NCT count and 95% | PPV all positives |
|---|---|---|---|---|---|---|---|
| Fixed rule M1 and E1a | Sensitivity | 0/3<br>0/7.72 | 0.0% | 0.00% to 0.00% | 0.00% to 0.00% | 0/3<br>0.00% to 99.36% | — |
| Fixed rule M1 and E1a | PPV | 0/0<br>0/0 | Not estimable | Not established | Not established | 0/0<br>0.00% to 100.00% | — |

#### Coverage denominators

| Encoder | Target | NCT audited | NCT with known | Candidate units | Unknown units | Census automatic positive |
|---|---|---|---|---|---|---|
| A | M1 | 140 | 58 | 145 | 83 | 55 |
| A | E1a | 140 | 68 | 145 | 70 | 4 |
| A | M1 and E1a | 140 | 65 | 145 | 73 | 4 |
| B | M1 | 140 | 58 | 145 | 83 | 39 |
| B | E1a | 140 | 68 | 145 | 70 | 1 |
| B | M1 and E1a | 140 | 65 | 145 | 73 | 0 |
| Fixed rule | M1 | 140 | 58 | 145 | 83 | 30 |
| Fixed rule | E1a | 140 | 68 | 145 | 70 | 0 |
| Fixed rule | M1 and E1a | 140 | 65 | 145 | 73 | 0 |

#### A∪B confirmed eligible

| Encoder target | Metric | Raw and weighted | Estimate | Formal unit 95% | Conditional unit 95% | NCT count and 95% | PPV all positives |
|---|---|---|---|---|---|---|---|
| A M1 | Accuracy | 52/58<br>567.4/584 | 97.2% | Not established | 0.87% to 99.97% | 50/56<br>30.47% to 99.47% | — |
| A M1 | Sensitivity | 9/10<br>28.2/31.63 | 89.1% | Not established | 0.05% to 99.19% | 8/9<br>1.88% to 99.80% | — |
| A M1 | PPV | 9/14<br>28.2/41.36 | 68.2% | 10.42% to 95.37% | Not established | 8/13<br>1.83% to 99.00% | 18.18% to 90.91% |
| A E1a | Accuracy | 68/71<br>719.87/727.6 | 98.9% | Not established | 1.22% to 99.98% | 63/66<br>37.45% to 99.76% | — |
| A E1a | Sensitivity | 3/6<br>3/10.72 | 28.0% | Not established | 0.02% to 50.00% | 3/6<br>0.63% to 99.36% | — |
| A E1a | PPV | 3/3<br>3/3 | 100.0% | 100.00% to 100.00% | Not established | 3/3<br>0.64% to 100.00% | 75.00% to 100.00% |
| A M1 and E1a | Accuracy | 66/68<br>717.87/724.6 | 99.1% | Not established | 1.21% to 99.99% | 61/63<br>37.34% to 99.84% | — |
| A M1 and E1a | Sensitivity | 1/3<br>1/7.72 | 12.9% | Not established | 0.01% to 33.33% | 1/3<br>0.21% to 99.57% | — |
| A M1 and E1a | PPV | 1/1<br>1/1 | 100.0% | 100.00% to 100.00% | Not established | 1/1<br>0.21% to 100.00% | 25.00% to 100.00% |
| B M1 | Accuracy | 50/58<br>560.68/584 | 96.0% | Not established | 0.86% to 99.96% | 49/56<br>30.29% to 99.38% | — |

| Encoder target | Metric | Raw and weighted | Estimate | Formal unit 95% | Conditional unit 95% | NCT count and 95% | PPV all positives |
|---|---|---|---|---|---|---|---|
| B M1 | Sensitivity | 7/10<br>21.32/31.63 | 67.4% | Not established | 0.04% to 96.15% | 7/9<br>1.45% to 99.59% | — |
| B M1 | PPV | 7/12<br>21.32/34.33 | 62.1% | 11.67% to 92.75% | Not established | 7/12<br>1.44% to 98.99% | 17.95% to 87.18% |
| B E1a | Accuracy | 66/71<br>717.87/727.6 | 98.7% | Not established | 1.21% to 99.97% | 61/66<br>37.19% to 99.59% | — |
| B E1a | Sensitivity | 1/6<br>1/10.72 | 9.3% | Not established | 0.01% to 16.67% | 1/6<br>0.21% to 98.94% | — |
| B E1a | PPV | 1/1<br>1/1 | 100.0% | 100.00% to 100.00% | Not established | 1/1<br>0.21% to 100.00% | 100.00% to 100.00% |
| B M1 and E1a | Accuracy | 65/68<br>716.87/724.6 | 98.9% | Not established | 1.20% to 99.98% | 60/63<br>37.20% to 99.76% | — |
| B M1 and E1a | Sensitivity | 0/3<br>0/7.72 | 0.0% | 0.00% to 0.00% | 0.00% to 0.00% | 0/3<br>0.00% to 99.36% | — |
| B M1 and E1a | PPV | 0/0<br>0/0 | Not estimable | Not established | Not established | 0/0<br>0.00% to 100.00% | — |
| Fixed rule M1 | Accuracy | 50/58<br>560.53/584 | 96.0% | Not established | 0.86% to 99.96% | 49/56<br>30.14% to 99.38% | — |
| Fixed rule M1 | Sensitivity | 6/10<br>17.88/31.63 | 56.5% | Not established | 0.03% to 94.74% | 6/9<br>1.23% to 99.39% | — |
| Fixed rule M1 | PPV | 6/10<br>17.88/27.61 | 64.8% | 10.71% to 93.75% | Not established | 6/10<br>1.24% to 99.19% | 20.00% to 86.67% |
| Fixed rule E1a | Accuracy | 65/71<br>716.87/727.6 | 98.5% | Not established | 1.20% to 99.97% | 60/66<br>37.06% to 99.51% | — |
| Fixed rule E1a | Sensitivity | 0/6<br>0/10.72 | 0.0% | 0.00% to 0.00% | 0.00% to 0.00% | 0/6<br>0.00% to 98.73% | — |
| Fixed rule E1a | PPV | 0/0<br>0/0 | Not estimable | Not established | Not established | 0/0<br>0.00% to 100.00% | — |
| Fixed rule M1 and E1a | Accuracy | 65/68<br>716.87/724.6 | 98.9% | Not established | 1.20% to 99.98% | 60/63<br>37.20% to 99.76% | — |
| Fixed rule M1 and E1a | Sensitivity | 0/3<br>0/7.72 | 0.0% | 0.00% to 0.00% | 0.00% to 0.00% | 0/3<br>0.00% to 99.36% | — |
| Fixed rule M1 and E1a | PPV | 0/0<br>0/0 | Not estimable | Not established | Not established | 0/0<br>0.00% to 100.00% | — |

#### Coverage denominators

| Encoder | Target | NCT audited | NCT with known | Candidate units | Unknown units | Census automatic positive |
|---|---|---|---|---|---|---|
| A | M1 | 140 | 56 | 71 | 13 | 55 |
| A | E1a | 140 | 66 | 71 | 0 | 4 |
| A | M1 and E1a | 140 | 63 | 71 | 3 | 4 |
| B | M1 | 140 | 56 | 71 | 13 | 39 |

| Encoder | Target | NCT audited | NCT with known | Candidate units | Unknown units | Census automatic positive |
| --- | --- | --- | --- | --- | --- | --- |
| B | E1a | 140 | 66 | 71 | 0 | 1 |
| B | M1 and E1a | 140 | 63 | 71 | 3 | 0 |
| Fixed rule | M1 | 140 | 56 | 71 | 13 | 30 |
| Fixed rule | E1a | 140 | 66 | 71 | 0 | 0 |
| Fixed rule | M1 and E1a | 140 | 63 | 71 | 3 | 0 |

#### A∪B prior pilot not seen

| Encoder target | Metric | Raw and weighted | Estimate | Formal unit 95% | Conditional unit 95% | NCT count and 95% | PPV all positives |
| --- | --- | --- | --- | --- | --- | --- | --- |
| A M1 | Accuracy | 48/53<br>583.79/598.88 | 97.5% | Not established | 0.79% to 99.97% | 42/47<br>24.34% to 99.45% | — |
| A M1 | Sensitivity | 7/8<br>21.47/24.91 | 86.2% | Not established | 0.04% to 99.14% | 6/7<br>1.26% to 99.80% | — |
| A M1 | PPV | 7/11<br>21.47/33.13 | 64.8% | 7.61% to 96.04% | Not established | 6/10<br>1.23% to 99.19% | 15.91% to 90.91% |
| A E1a | Accuracy | 63/66<br>734.75/742.48 | 99.0% | Not established | 1.14% to 99.98% | 51/53<br>28.89% to 99.79% | — |
| A E1a | Sensitivity | 3/6<br>3/10.72 | 28.0% | Not established | 0.02% to 50.00% | 4/6<br>0.84% to 99.58% | — |
| A E1a | PPV | 3/3<br>3/3 | 100.0% | 100.00% to 100.00% | Not established | 4/4<br>0.85% to 100.00% | 75.00% to 100.00% |
| A M1 and E1a | Accuracy | 61/63<br>732.75/739.48 | 99.1% | Not established | 1.13% to 99.99% | 48/50<br>28.57% to 99.79% | — |
| A M1 and E1a | Sensitivity | 1/3<br>1/7.72 | 12.9% | Not established | 0.01% to 33.33% | 1/3<br>0.21% to 99.57% | — |
| A M1 and E1a | PPV | 1/1<br>1/1 | 100.0% | 100.00% to 100.00% | Not established | 1/1<br>0.21% to 100.00% | 25.00% to 100.00% |
| B M1 | Accuracy | 46/53<br>577.06/598.88 | 96.4% | Not established | 0.78% to 99.96% | 42/47<br>24.53% to 99.45% | — |
| B M1 | Sensitivity | 5/8<br>14.6/24.91 | 58.6% | Not established | 0.03% to 95.83% | 6/7<br>1.26% to 99.80% | — |
| B M1 | PPV | 5/9<br>14.6/26.11 | 55.9% | 8.77% to 93.44% | Not established | 6/10<br>1.24% to 99.19% | 16.67% to 86.67% |
| B E1a | Accuracy | 61/66<br>732.75/742.48 | 98.7% | Not established | 1.13% to 99.97% | 48/53<br>28.44% to 99.47% | — |
| B E1a | Sensitivity | 1/6<br>1/10.72 | 9.3% | Not established | 0.01% to 16.67% | 1/6<br>0.21% to 98.94% | — |
| B E1a | PPV | 1/1<br>1/1 | 100.0% | 100.00% to 100.00% | Not established | 1/1<br>0.21% to 100.00% | 100.00% to 100.00% |
| B M1 and E1a | Accuracy | 60/63<br>731.75/739.48 | 99.0% | Not established | 1.12% to 99.98% | 47/50<br>28.42% to 99.68% | — |

| Encoder target | Metric | Raw and weighted | Estimate | Formal unit 95% | Conditional unit 95% | NCT count and 95% | PPV all positives |
| --- | --- | --- | --- | --- | --- | --- | --- |
| B M1 and E1a | Sensitivity | 0/3<br>0/7.72 | 0.0% | 0.00% to 0.00% | 0.00% to 0.00% | 0/3<br>0.00% to 99.36% | — |
| B M1 and E1a | PPV | 0/0<br>0/0 | Not estimable | Not established | Not established | 0/0<br>0.00% to 100.00% | — |
| Fixed rule M1 | Accuracy | 46/53<br>576.91/598.88 | 96.3% | Not established | 0.78% to 99.96% | 41/47<br>24.11% to 99.34% | — |
| Fixed rule M1 | Sensitivity | 4/8<br>11.16/24.91 | 44.8% | Not established | 0.02% to 94.29% | 4/7<br>0.83% to 99.38% | — |
| Fixed rule M1 | PPV | 4/7<br>11.16/19.38 | 57.6% | 7.55% to 94.64% | Not established | 4/7<br>0.83% to 99.38% | 18.18% to 86.36% |
| Fixed rule E1a | Accuracy | 60/66<br>731.75/742.48 | 98.6% | Not established | 1.12% to 99.97% | 47/53<br>28.29% to 99.37% | — |
| Fixed rule E1a | Sensitivity | 0/6<br>0/10.72 | 0.0% | 0.00% to 0.00% | 0.00% to 0.00% | 0/6<br>0.00% to 98.73% | — |
| Fixed rule E1a | PPV | 0/0<br>0/0 | Not estimable | Not established | Not established | 0/0<br>0.00% to 100.00% | — |
| Fixed rule M1 and E1a | Accuracy | 60/63<br>731.75/739.48 | 99.0% | Not established | 1.12% to 99.98% | 47/50<br>28.42% to 99.68% | — |
| Fixed rule M1 and E1a | Sensitivity | 0/3<br>0/7.72 | 0.0% | 0.00% to 0.00% | 0.00% to 0.00% | 0/3<br>0.00% to 99.36% | — |
| Fixed rule M1 and E1a | PPV | 0/0<br>0/0 | Not estimable | Not established | Not established | 0/0<br>0.00% to 100.00% | — |

Coverage denominators

| Encoder | Target | NCT audited | NCT with known | Candidate units | Unknown units | Census automatic positive |
| --- | --- | --- | --- | --- | --- | --- |
| A | M1 | 127 | 49 | 129 | 76 | 44 |
| A | E1a | 127 | 59 | 129 | 63 | 4 |
| A | M1 and E1a | 127 | 56 | 129 | 66 | 4 |
| B | M1 | 127 | 49 | 129 | 76 | 30 |
| B | E1a | 127 | 59 | 129 | 63 | 1 |
| B | M1 and E1a | 127 | 56 | 129 | 66 | 0 |
| Fixed rule | M1 | 127 | 49 | 129 | 76 | 22 |
| Fixed rule | E1a | 127 | 59 | 129 | 63 | 0 |
| Fixed rule | M1 and E1a | 127 | 56 | 129 | 66 | 0 |

#### C conditional knee

| Encoder target | Metric | Raw and weighted | Estimate | Formal unit 95% | Conditional unit 95% | NCT count and 95% | PPV all positives |
| --- | --- | --- | --- | --- | --- | --- | --- |
| A M1 | Accuracy | 0/0<br>0/0 | Not estimable | Not established | 0.00% to 100.00% | 0/0<br>0.00% to 100.00% | — |

| Encoder target | Metric | Raw and weighted | Estimate | Formal unit 95% | Conditional unit 95% | NCT count and 95% | PPV all positives |
| --- | --- | --- | --- | --- | --- | --- | --- |
| A M1 | Sensitivity | 0/0<br>0/0 | Not estimable | Not established | 0.00% to 0.00% | 0/0<br>0.00% to 100.00% | — |
| A M1 | PPV | 0/0<br>0/0 | Not estimable | Not established | Not established | 0/0<br>0.00% to 100.00% | — |
| A E1a | Accuracy | 1/1<br>24/24 | 100.0% | Not established | 0.09% to 100.00% | 0/0<br>0.00% to 100.00% | — |
| A E1a | Sensitivity | 0/0<br>0/0 | Not estimable | Not established | 0.00% to 0.00% | 0/0<br>0.00% to 100.00% | — |
| A E1a | PPV | 0/0<br>0/0 | Not estimable | Not established | Not established | 0/0<br>0.00% to 100.00% | — |
| A M1 and E1a | Accuracy | 1/1<br>24/24 | 100.0% | Not established | 0.09% to 100.00% | 0/0<br>0.00% to 100.00% | — |
| A M1 and E1a | Sensitivity | 0/0<br>0/0 | Not estimable | Not established | 0.00% to 0.00% | 0/0<br>0.00% to 100.00% | — |
| A M1 and E1a | PPV | 0/0<br>0/0 | Not estimable | Not established | Not established | 0/0<br>0.00% to 100.00% | — |
| B M1 | Accuracy | 0/0<br>0/0 | Not estimable | Not established | 0.00% to 100.00% | 0/0<br>0.00% to 100.00% | — |
| B M1 | Sensitivity | 0/0<br>0/0 | Not estimable | Not established | 0.00% to 0.00% | 0/0<br>0.00% to 100.00% | — |
| B M1 | PPV | 0/0<br>0/0 | Not estimable | Not established | Not established | 0/0<br>0.00% to 100.00% | — |
| B E1a | Accuracy | 1/1<br>24/24 | 100.0% | Not established | 0.09% to 100.00% | 0/0<br>0.00% to 100.00% | — |
| B E1a | Sensitivity | 0/0<br>0/0 | Not estimable | Not established | 0.00% to 0.00% | 0/0<br>0.00% to 100.00% | — |
| B E1a | PPV | 0/0<br>0/0 | Not estimable | Not established | Not established | 0/0<br>0.00% to 100.00% | — |
| B M1 and E1a | Accuracy | 1/1<br>24/24 | 100.0% | Not established | 0.09% to 100.00% | 0/0<br>0.00% to 100.00% | — |
| B M1 and E1a | Sensitivity | 0/0<br>0/0 | Not estimable | Not established | 0.00% to 0.00% | 0/0<br>0.00% to 100.00% | — |
| B M1 and E1a | PPV | 0/0<br>0/0 | Not estimable | Not established | Not established | 0/0<br>0.00% to 100.00% | — |
| Fixed rule M1 | Accuracy | 0/0<br>0/0 | Not estimable | Not established | 0.00% to 100.00% | 0/0<br>0.00% to 100.00% | — |

| Encoder target | Metric | Raw and weighted | Estimate | Formal unit 95% | Conditional unit 95% | NCT count and 95% | PPV all positives |
|---|---|---|---|---|---|---|---|
| Fixed rule M1 | Sensitivity | 0/0<br>0/0 | Not estimable | Not established | 0.00% to 0.00% | 0/0<br>0.00% to 100.00% | — |
| Fixed rule M1 | PPV | 0/0<br>0/0 | Not estimable | Not established | Not established | 0/0<br>0.00% to 100.00% | — |
| Fixed rule E1a | Accuracy | 1/1<br>24/24 | 100.0% | Not established | 0.09% to 100.00% | 0/0<br>0.00% to 100.00% | — |
| Fixed rule E1a | Sensitivity | 0/0<br>0/0 | Not estimable | Not established | 0.00% to 0.00% | 0/0<br>0.00% to 100.00% | — |
| Fixed rule E1a | PPV | 0/0<br>0/0 | Not estimable | Not established | Not established | 0/0<br>0.00% to 100.00% | — |
| Fixed rule M1 and E1a | Accuracy | 1/1<br>24/24 | 100.0% | Not established | 0.09% to 100.00% | 0/0<br>0.00% to 100.00% | — |
| Fixed rule M1 and E1a | Sensitivity | 0/0<br>0/0 | Not estimable | Not established | 0.00% to 0.00% | 0/0<br>0.00% to 100.00% | — |
| Fixed rule M1 and E1a | PPV | 0/0<br>0/0 | Not estimable | Not established | Not established | 0/0<br>0.00% to 100.00% | — |

Coverage denominators

| Encoder | Target | NCT audited | NCT with known | Candidate units | Unknown units | Census automatic positive |
|---|---|---|---|---|---|---|
| A | M1 | 5 | 0 | 8 | 8 | 0 |
| A | E1a | 5 | 1 | 8 | 7 | 0 |
| A | M1 and E1a | 5 | 1 | 8 | 7 | 0 |
| B | M1 | 5 | 0 | 8 | 8 | 0 |
| B | E1a | 5 | 1 | 8 | 7 | 0 |
| B | M1 and E1a | 5 | 1 | 8 | 7 | 0 |
| Fixed rule | M1 | 5 | 0 | 8 | 8 | 0 |
| Fixed rule | E1a | 5 | 1 | 8 | 7 | 0 |
| Fixed rule | M1 and E1a | 5 | 1 | 8 | 7 | 0 |

#### C conditional AD

| Encoder target | Metric | Raw and weighted | Estimate | Formal unit 95% | Conditional unit 95% | NCT count and 95% | PPV all positives |
|---|---|---|---|---|---|---|---|
| A M1 | Accuracy | 0/0<br>0/0 | Not estimable | Not established | 0.00% to 100.00% | 0/0<br>0.00% to 100.00% | — |
| A M1 | Sensitivity | 0/0<br>0/0 | Not estimable | Not established | 0.00% to 0.00% | 0/0<br>0.00% to 100.00% | — |
| A M1 | PPV | 0/0<br>0/0 | Not estimable | Not established | Not established | 0/0<br>0.00% to 100.00% | — |

| Encoder target | Metric | Raw and weighted | Estimate | Formal unit 95% | Conditional unit 95% | NCT count and 95% | PPV all positives |
|---|---|---|---|---|---|---|---|
| A E1a | Accuracy | 1/2<br>24/48 | 50.0% | Not established | 0.07% to 99.93% | 1/2<br>1.10% to 98.90% | — |
| A E1a | Sensitivity | 0/1<br>0/24 | 0.0% | 0.00% to 0.00% | 0.00% to 0.00% | 0/1<br>0.00% to 98.55% | — |
| A E1a | PPV | 0/0<br>0/0 | Not estimable | Not established | Not established | 0/0<br>0.00% to 100.00% | — |
| A M1 and E1a | Accuracy | 1/1<br>24/24 | 100.0% | Not established | 0.07% to 100.00% | 1/1<br>1.45% to 100.00% | — |
| A M1 and E1a | Sensitivity | 0/0<br>0/0 | Not estimable | Not established | 0.00% to 0.00% | 0/0<br>0.00% to 100.00% | — |
| A M1 and E1a | PPV | 0/0<br>0/0 | Not estimable | Not established | Not established | 0/0<br>0.00% to 100.00% | — |
| B M1 | Accuracy | 0/0<br>0/0 | Not estimable | Not established | 0.00% to 100.00% | 0/0<br>0.00% to 100.00% | — |
| B M1 | Sensitivity | 0/0<br>0/0 | Not estimable | Not established | 0.00% to 0.00% | 0/0<br>0.00% to 100.00% | — |
| B M1 | PPV | 0/0<br>0/0 | Not estimable | Not established | Not established | 0/0<br>0.00% to 100.00% | — |
| B E1a | Accuracy | 1/2<br>24/48 | 50.0% | Not established | 0.07% to 99.93% | 1/2<br>1.10% to 98.90% | — |
| B E1a | Sensitivity | 0/1<br>0/24 | 0.0% | 0.00% to 0.00% | 0.00% to 0.00% | 0/1<br>0.00% to 98.55% | — |
| B E1a | PPV | 0/0<br>0/0 | Not estimable | Not established | Not established | 0/0<br>0.00% to 100.00% | — |
| B M1 and E1a | Accuracy | 1/1<br>24/24 | 100.0% | Not established | 0.07% to 100.00% | 1/1<br>1.45% to 100.00% | — |
| B M1 and E1a | Sensitivity | 0/0<br>0/0 | Not estimable | Not established | 0.00% to 0.00% | 0/0<br>0.00% to 100.00% | — |
| B M1 and E1a | PPV | 0/0<br>0/0 | Not estimable | Not established | Not established | 0/0<br>0.00% to 100.00% | — |
| Fixed rule M1 | Accuracy | 0/0<br>0/0 | Not estimable | Not established | 0.00% to 100.00% | 0/0<br>0.00% to 100.00% | — |
| Fixed rule M1 | Sensitivity | 0/0<br>0/0 | Not estimable | Not established | 0.00% to 0.00% | 0/0<br>0.00% to 100.00% | — |
| Fixed rule M1 | PPV | 0/0<br>0/0 | Not estimable | Not established | Not established | 0/0<br>0.00% to 100.00% | — |
| Fixed rule E1a | Accuracy | 1/2<br>24/48 | 50.0% | Not established | 0.07% to 99.93% | 1/2<br>1.10% to 98.90% | — |

| Encoder target | Metric | Raw and weighted | Estimate | Formal unit 95% | Conditional unit 95% | NCT count and 95% | PPV all positives |
| --- | --- | --- | --- | --- | --- | --- | --- |
| Fixed rule E1a | Sensitivity | 0/1<br>0/24 | 0.0% | 0.00% to 0.00% | 0.00% to 0.00% | 0/1<br>0.00% to 98.55% | — |
| Fixed rule E1a | PPV | 0/0<br>0/0 | Not estimable | Not established | Not established | 0/0<br>0.00% to 100.00% | — |
| Fixed rule M1 and E1a | Accuracy | 1/1<br>24/24 | 100.0% | Not established | 0.07% to 100.00% | 1/1<br>1.45% to 100.00% | — |
| Fixed rule M1 and E1a | Sensitivity | 0/0<br>0/0 | Not estimable | Not established | 0.00% to 0.00% | 0/0<br>0.00% to 100.00% | — |
| Fixed rule M1 and E1a | PPV | 0/0<br>0/0 | Not estimable | Not established | Not established | 0/0<br>0.00% to 100.00% | — |

#### Coverage denominators

| Encoder | Target | NCT audited | NCT with known | Candidate units | Unknown units | Census automatic positive |
| --- | --- | --- | --- | --- | --- | --- |
| A | M1 | 5 | 0 | 8 | 8 | 0 |
| A | E1a | 5 | 2 | 8 | 6 | 0 |
| A | M1 and E1a | 5 | 1 | 8 | 7 | 0 |
| B | M1 | 5 | 0 | 8 | 8 | 0 |
| B | E1a | 5 | 2 | 8 | 6 | 0 |
| B | M1 and E1a | 5 | 1 | 8 | 7 | 0 |
| Fixed rule | M1 | 5 | 0 | 8 | 8 | 0 |
| Fixed rule | E1a | 5 | 2 | 8 | 6 | 0 |
| Fixed rule | M1 and E1a | 5 | 1 | 8 | 7 | 0 |

#### C conditional combined

| Encoder target | Metric | Raw and weighted | Estimate | Formal unit 95% | Conditional unit 95% | NCT count and 95% | PPV all positives |
| --- | --- | --- | --- | --- | --- | --- | --- |
| A M1 | Accuracy | 0/0<br>0/0 | Not estimable | Not established | 0.00% to 100.00% | 0/0<br>0.00% to 100.00% | — |
| A M1 | Sensitivity | 0/0<br>0/0 | Not estimable | Not established | 0.00% to 0.00% | 0/0<br>0.00% to 100.00% | — |
| A M1 | PPV | 0/0<br>0/0 | Not estimable | Not established | Not established | 0/0<br>0.00% to 100.00% | — |
| A E1a | Accuracy | 2/3<br>48/72 | 66.7% | Not established | 0.08% to 99.96% | 1/2<br>0.58% to 99.42% | — |
| A E1a | Sensitivity | 0/1<br>0/24 | 0.0% | 0.00% to 0.00% | 0.00% to 0.00% | 0/1<br>0.00% to 99.34% | — |
| A E1a | PPV | 0/0<br>0/0 | Not estimable | Not established | Not established | 0/0<br>0.00% to 100.00% | — |
| A M1 and E1a | Accuracy | 2/2<br>48/48 | 100.0% | Not established | 0.08% to 100.00% | 1/1<br>0.66% to 100.00% | — |

| Encoder target | Metric | Raw and weighted | Estimate | Formal unit 95% | Conditional unit 95% | NCT count and 95% | PPV all positives |
| --- | --- | --- | --- | --- | --- | --- | --- |
| A M1 and E1a | Sensitivity | 0/0<br>0/0 | Not estimable | Not established | 0.00% to 0.00% | 0/0<br>0.00% to 100.00% | — |
| A M1 and E1a | PPV | 0/0<br>0/0 | Not estimable | Not established | Not established | 0/0<br>0.00% to 100.00% | — |
| B M1 | Accuracy | 0/0<br>0/0 | Not estimable | Not established | 0.00% to 100.00% | 0/0<br>0.00% to 100.00% | — |
| B M1 | Sensitivity | 0/0<br>0/0 | Not estimable | Not established | 0.00% to 0.00% | 0/0<br>0.00% to 100.00% | — |
| B M1 | PPV | 0/0<br>0/0 | Not estimable | Not established | Not established | 0/0<br>0.00% to 100.00% | — |
| B E1a | Accuracy | 2/3<br>48/72 | 66.7% | Not established | 0.08% to 99.96% | 1/2<br>0.58% to 99.42% | — |
| B E1a | Sensitivity | 0/1<br>0/24 | 0.0% | 0.00% to 0.00% | 0.00% to 0.00% | 0/1<br>0.00% to 99.34% | — |
| B E1a | PPV | 0/0<br>0/0 | Not estimable | Not established | Not established | 0/0<br>0.00% to 100.00% | — |
| B M1 and E1a | Accuracy | 2/2<br>48/48 | 100.0% | Not established | 0.08% to 100.00% | 1/1<br>0.66% to 100.00% | — |
| B M1 and E1a | Sensitivity | 0/0<br>0/0 | Not estimable | Not established | 0.00% to 0.00% | 0/0<br>0.00% to 100.00% | — |
| B M1 and E1a | PPV | 0/0<br>0/0 | Not estimable | Not established | Not established | 0/0<br>0.00% to 100.00% | — |
| Fixed rule M1 | Accuracy | 0/0<br>0/0 | Not estimable | Not established | 0.00% to 100.00% | 0/0<br>0.00% to 100.00% | — |
| Fixed rule M1 | Sensitivity | 0/0<br>0/0 | Not estimable | Not established | 0.00% to 0.00% | 0/0<br>0.00% to 100.00% | — |
| Fixed rule M1 | PPV | 0/0<br>0/0 | Not estimable | Not established | Not established | 0/0<br>0.00% to 100.00% | — |
| Fixed rule E1a | Accuracy | 2/3<br>48/72 | 66.7% | Not established | 0.08% to 99.96% | 1/2<br>0.58% to 99.42% | — |
| Fixed rule E1a | Sensitivity | 0/1<br>0/24 | 0.0% | 0.00% to 0.00% | 0.00% to 0.00% | 0/1<br>0.00% to 99.34% | — |
| Fixed rule E1a | PPV | 0/0<br>0/0 | Not estimable | Not established | Not established | 0/0<br>0.00% to 100.00% | — |
| Fixed rule M1 and E1a | Accuracy | 2/2<br>48/48 | 100.0% | Not established | 0.08% to 100.00% | 1/1<br>0.66% to 100.00% | — |
| Fixed rule M1 and E1a | Sensitivity | 0/0<br>0/0 | Not estimable | Not established | 0.00% to 0.00% | 0/0<br>0.00% to 100.00% | — |

| Encoder target | Metric | Raw and weighted | Estimate | Formal unit 95% | Conditional unit 95% | NCT count and 95% | PPV all positives |
| --- | --- | --- | --- | --- | --- | --- | --- |
| Fixed rule M1 and E1a | PPV | 0/0<br>0/0 | Not estimable | Not established | Not established | 0/0<br>0.00% to 100.00% | — |

Coverage denominators

| Encoder | Target | NCT audited | NCT with known | Candidate units | Unknown units | Census automatic positive |
| --- | --- | --- | --- | --- | --- | --- |
| A | M1 | 10 | 0 | 16 | 16 | 0 |
| A | E1a | 10 | 3 | 16 | 13 | 0 |
| A | M1 and E1a | 10 | 2 | 16 | 14 | 0 |
| B | M1 | 10 | 0 | 16 | 16 | 0 |
| B | E1a | 10 | 3 | 16 | 13 | 0 |
| B | M1 and E1a | 10 | 2 | 16 | 14 | 0 |
| Fixed rule | M1 | 10 | 0 | 16 | 16 | 0 |
| Fixed rule | E1a | 10 | 3 | 16 | 13 | 0 |
| Fixed rule | M1 and E1a | 10 | 2 | 16 | 14 | 0 |

The separate C diagnostics were conditional on the realized first-stage study draws. Knee osteoarthritis contributed 120/675 and Alzheimer disease 120/753 in stage 1. The probability of verification within each draw was 5/120. The 17 keyword records had zero verified human labels. Counts of automatic eligibility were A 6, B 10 and fixed 5. Each had 0 automatic M1, E1a and joint positives.

**Shared misses M1** observed 0 units across 0 NCTs. Weighted estimate 0 units. Formal NCT 95% count range 0 to 431. Provisional-unit range 0 to 14,374.

**Shared misses E1a** observed 2 units across 2 NCTs. Weighted estimate 6.72 units. Formal NCT 95% count range 2 to 439. Provisional-unit range 2 to 14,382.

**Shared misses M1 and E1a** observed 2 units across 2 NCTs. Weighted estimate 6.72 units. Formal NCT 95% count range 2 to 439. Provisional-unit range 2 to 14,382.

##### eTable 3. Post Hoc M1 Share of Confirmed Eligible Units

| Quantity | Denominator or assumption | Estimate or range |
| --- | --- | --- |
| Corrected unit ratio | 33.03/798.7 | Point 4.14% |
| Observed unit ratio | 10/71 | Point 14.08% |
| Paired linearized unit diagnostic | Original risk × path cells, all audited main-frame NCTs | 2.02% to 6.25% |
| Conditional sparse unit scenario | max(1, A rows + I rows) | 0.00% to 100.00% |
| Formal sparse unit interval | Verified unit ceiling unavailable | Not established |
| Descriptive NCT target | NCTs with M1 / eligible NCTs. Observed 9/66 | 0.80% to 100.00% |

Paired linearized SE 1.079%. The untruncated interval is a diagnostic because the sparse rule is triggered. Exact unit scenario simultaneous tests 343, $\alpha$ per test 1/6860. Descriptive NCT family 27 tests, $\alpha$ per test 1/540. NCT count ranges were 10 to 517 for M1 and 281 to 1,248 for eligibility.

Stratified variance of M1 correction 65.05, eligible correction 8,492.43, covariance 64.8, and variance of the linearized numerator 74.21.

| Risk × path | N | n | Zero paired residuals | FPC | Weighted covariance | Weighted variance of z |
| --- | --- | --- | --- | --- | --- | --- |
| S1/A_common_only | 2 | 2 | 1 | 0 | 0 | 0 |
| S1/A_focus_no_B | 3 | 3 | 2 | 0 | 0 | 0 |
| S2/A_common_only | 23 | 7 | 6 | 0.7 | 0 | 7.51 |
| S2/A_focus_no_B | 55 | 16 | 12 | 0.71 | 64.8 | 52.41 |
| S2/B | 3 | 2 | 0 | 0.33 | 0 | 0 |
| S3/A_common_only | 920 | 23 | 16 | 0.97 | 0 | 13.58 |
| S3/A_focus_no_B | 138 | 5 | 5 | 0.96 | 0 | 0 |
| S3/B | 19 | 2 | 2 | 0.89 | 0 | 0 |
| S4/A_common_only | 573 | 64 | 59 | 0.89 | 0 | 0.62 |
| S4/A_focus_no_B | 104 | 13 | 12 | 0.88 | 0 | 0.1 |
| S4/B | 10 | 3 | 3 | 0.7 | 0 | 0 |

| Assignment scenario | M1 / eligible |
| --- | --- |
| All eligible M_UNKNOWN remain non-M1 | 4.14% |
| All eligible M_UNKNOWN are assigned to M1 | 21.54% |
| Pending qualification or path all remain out | 4.14% |
| Pending qualification or path all enter with recorded M | 4.65% |
| Only pending non-M1 or M_UNKNOWN enter | 3.89% |
| Only pending known M1 enter | 4.94% |

Assignments use the auditable roster and are reported without a confidence level.

#### eTable 4. Post Hoc Mechanism Composition of Confirmed Eligible Units

| Class | Human sample | Fixed sample | Fixed census | HT residual | Corrected count | Share of non-M1 |
| --- | --- | --- | --- | --- | --- | --- |
| M1 | 10 | 11 | 30 | 3.03 | 33.03 | — |
| M2 | 48 | 40 | 407 | 219.68 | 626.68 | 81.85% |
| M_UNKNOWN | 13 | 6 | 50 | 89 | 139 | 18.15% |
| M_NONE | 0 | 0 | 0 | 0 | 0 | 0.00% |

Non-M1 denominator 765.68 corrected units and 61 sample units. Signed class estimates reconcile to 798.7 eligible units. An eligible fixed rule DEFER was included in the auxiliary M_UNKNOWN bucket for this partition. Independently unresolved eligibility was kept outside these totals.

| Pending or out of route | Sample units | HT count |
| --- | --- | --- |
| Definite route exclusion | 99 | 1,699.16 |
| Pending M1 | 2 | 6.72 |
| Pending M2 | 1 | 8.95 |
| Pending M_UNKNOWN | 5 | 41.29 |
| Pending M_NONE | 0 | 0 |

#### eTable 5. Post Hoc Mechanism and E Category Margins Among Confirmed M1 Units

Base 10 units from 9 distinct NCTs. 10 family assignments. 0 units explicitly had multiple families. NCT counts are deduplicated within each row.

| Mechanism family | Units | Distinct NCTs |
| --- | --- | --- |
| Senescent-cell clearance or SASP suppression | 5 | 4 |
| Nutrient sensing or mTOR | 2 | 2 |
| Direct NAD metabolism | 3 | 3 |
| Proteostasis, autophagy, or mitochondrial quality control | 0 | 0 |
| Cellular or epigenetic reprogramming | 0 | 0 |
| Other explicitly predeclared hallmark | 0 | 0 |
| Unclassified | 0 | 0 |

| Outcome category | Units | Distinct NCTs |
| --- | --- | --- |
| E1a | 3 | 3 |
| E1b | 0 | 0 |
| E2 | 0 | 0 |
| E3 | 0 | 0 |
| E_SINGLE_UNMAPPED | 1 | 1 |
| E_SPK | 2 | 2 |
| E_OTHER | 4 | 3 |
| E_UNKNOWN | 0 | 0 |

The family-by-E cross-classification is suppressed due to small cells and identification by subtraction. Both margins are shown in full.

#### eTable 6. Post Hoc Taxonomy of Detection and Misses

### M1

140 audited NCTs. Reference-positive, negative and unknown denominators were 10, 52 and 83 units, respectively. These occurred in 9, 49 and 52 NCTs, respectively. NCT status counts can overlap.

| Observed state | Model A | Model B | Fixed rule |
| --- | --- | --- | --- |
| Automatic positive with unknown reference | 5 | 3 | 1 |
| Unknown reference without automatic positive | 78 | 80 | 82 |
| Known negative without automatic positive | 47 | 47 | 48 |
| False positive among known negatives | 5 | 5 | 4 |
| Explicit nonpositive | 1 | 1 | 0 |
| Detected known positive | 9 | 7 | 6 |
| Explicitly excluded | 0 | 0 | 0 |
| Absent or unmatched unit | 0 | 2 | 2 |
| DEFER or unresolved field | 0 | 0 | 2 |
| Missing first version | 0 | 0 | 0 |
| No valid response | 0 | 0 | 0 |

Joint missed positives across the two individual models: 0/10. Fixed PPV known reference denominator: 10. A zero denominator is shown as not estimable.

### E1a

140 audited NCTs. Reference-positive, negative and unknown denominators were 6, 69 and 70 units, respectively. These occurred in 6, 62 and 46 NCTs, respectively. NCT status counts can overlap.

| Observed state | Model A | Model B | Fixed rule |
| --- | --- | --- | --- |
| Detected known positive | 3 | 1 | 0 |
| Unknown reference without automatic positive | 69 | 70 | 70 |
| Known negative without automatic positive | 69 | 69 | 69 |
| Absent or unmatched unit | 1 | 0 | 1 |
| Automatic positive with unknown reference | 1 | 0 | 0 |
| Explicit nonpositive | 2 | 5 | 2 |
| Explicitly excluded | 0 | 0 | 0 |
| DEFER or unresolved field | 0 | 0 | 3 |
| Missing first version | 0 | 0 | 0 |
| No valid response | 0 | 0 | 0 |
| False positive among known negatives | 0 | 0 | 0 |

Joint missed positives across the two individual models: 2/6. Fixed PPV known reference denominator: 0. A zero denominator is shown as not estimable.

| Shared reason pair in order A and B | Units |
| --- | --- |
| Explicit nonpositive / Explicit nonpositive | 2 |

##### M1 and E1a

140 audited NCTs. Reference-positive, negative and unknown denominators were 3, 69 and 73 units, respectively. These occurred in 3, 62 and 48 NCTs, respectively. NCT status counts can overlap.

| Observed state | Model A | Model B | Fixed rule |
| --- | --- | --- | --- |
| Automatic positive with unknown reference | 3 | 0 | 0 |
| Unknown reference without automatic positive | 70 | 73 | 73 |
| Known negative without automatic positive | 69 | 69 | 69 |
| Detected known positive | 1 | 0 | 0 |
| Explicit nonpositive | 2 | 3 | 2 |
| Explicitly excluded | 0 | 0 | 0 |
| Absent or unmatched unit | 0 | 0 | 0 |
| DEFER or unresolved field | 0 | 0 | 1 |
| Missing first version | 0 | 0 | 0 |
| No valid response | 0 | 0 | 0 |
| False positive among known negatives | 0 | 0 | 0 |

Joint missed positives across the two individual models: 2/3. Fixed PPV known reference denominator: 0. A zero denominator is shown as not estimable.

| Shared reason pair in order A and B | Units |
| --- | --- |
| Explicit nonpositive / Explicit nonpositive | 2 |

#### eTable 7. Post Hoc Fixed Rule Treatment of Single Model Positives

Counts refer to all 1850 main-frame NCTs. The fixed rule had at least one DEFER in 1075 NCTs. A fixed negative or DEFER never supplies a human reference label. The cross-classification by mechanism family and error was suppressed using the specified small-cell rule.

### M1

| Model signal, companion status and fixed disposition | Units | Distinct NCTs |
| --- | --- | --- |
| Both models / Fixed positive | 30 | 27 |
| A / Absent or unmatched unit / Fixed DEFER | 16 | 13 |
| B / Explicit nonpositive / Fixed DEFER | 5 | 5 |
| B / Absent or unmatched unit / Fixed DEFER | 3 | 2 |
| A / Explicit nonpositive / Fixed DEFER | 7 | 7 |
| B / DEFER or unresolved field / Fixed DEFER | 1 | 1 |
| A / DEFER or unresolved field / Fixed DEFER | 1 | 1 |
| A / No valid response / Fixed DEFER | 1 | 1 |

Full-frame automatic-positive counts for A, B and fixed were 55, 39, 30.

### E1a

| Model signal, companion status and fixed disposition | Units | Distinct NCTs |
| --- | --- | --- |
| A / Explicit nonpositive / Fixed DEFER | 3 | 3 |
| B / Absent or unmatched unit / Fixed DEFER | 1 | 1 |
| A / Absent or unmatched unit / Fixed DEFER | 1 | 1 |

Full-frame automatic-positive counts for A, B and fixed were 4, 1, 0.

##### M1 and E1a

| Model signal, companion status and fixed disposition | Units | Distinct NCTs |
| --- | --- | --- |
| A / Explicit nonpositive / Fixed DEFER | 3 | 3 |
| A / Absent or unmatched unit / Fixed DEFER | 1 | 1 |

Full-frame automatic-positive counts for A, B and fixed were 4, 0, 0.

#### eTable 8. Dates, Exposures, and Changes

| UTC | Event | Evidence and interpretation |
| --- | --- | --- |
| 2026-11-20 23:40:38 | Active dual-snapshot amendment froze | Two same-provider fixed snapshots replaced the historical two-provider design before registration. Frozen prompts and codebook |
| 2026-11-21 00:34:00 | OSF registration vpfmh | Embargo and approval reported by investigator. The public endpoint did not disclose attachments |
| 2026-11-21 04:47:06 | Formal execution authorized | Signed run lock preceded logged coding |
| 2026-11-21 04:47:17 | First logged formal attempt | Effective raw request archive |
| 2026-11-21 07:39:09 | Network recovery supplement | Same payload retried under an investigator-authorized recovery rule, including a separate recovery round |

| UTC | Event | Evidence and interpretation |
| --- | --- | --- |
| 2026-11-21 07:57:47 | Invalid response supplement | Original local-rule failure retained. Subsequent incomplete, refusal or incompatible fields handled as no valid classification under the threshold policy |
| 2026-11-21 10:49:55 | Model output lock | Both snapshots, raw request-response manifests and frozen flags checked |
| 2026-11-21 10:49:56 | One-time draw and replay | Risk and route cells locked before sampling |
| 2026-11-22 23:31:44 | Independent investigator file locked | Complete blind form |
| 2026-11-22 23:54:17 | Independent physician file locked | Verified source chain and language tool use recorded |
| 2026-11-24 10:28:23 | Scope and roster adjudication locked | Both coders confirmed corrected roster and source links |
| 2026-11-24 22:58:59 | Final human adjudication locked | All 502 entries verified before model and reference linkage |
| 2026-11-25 00:07:09 | Expansion declined and supplement locked | Trigger met. Frozen 0/15/45 expansion expected 0.26 to 0.29 extra M1 units in the review base case. First-round results already known |
| 2026-11-25 00:07:11 | Post hoc analysis completed | Same reference, weights and output lock, without a new draw |

Before adjudication, the alignment check was corrected to use source intervention as well as arm identifiers. Original and corrected agreement estimates were preserved. The primary gates remained failed. The initial AI-labeled clinician draft was not imported as the reference. The investigator clarified that a language tool polished rationale wording. Clinical classifications were independently made. The formal file and its provenance were verified before locking.

There was no conditional expansion, exploratory recoding, prompt repair, model replacement or change to the primary analysis. The full first-round output was known before the plan for the descriptive supplement. The full post hoc output, including small-cell disclosure decisions, is supplied with this manuscript. The local editorial copy contains the byte-identical OSF attachments. Both OSF registrations were made public on December 5, 2026.

#### Post hoc extension results

The frozen extension summary records 76 completed extension audits, all with usable first public versions, and 0 broken joins. No first-wave reference labels were reclassified. All tables that follow are from the registered post hoc extension except eTable 16.

**eTable 9. Preadjudication coverage and unit pairing**

| Measure | All extension records | Extension S2 | Interleaved S3/S4 |
| --- | --- | --- | --- |
| Registrations | 76 | 56 | 20 |
| With roster units | 76 | 56 | 20 |
| With matched units | 74 | 55 | 19 |
| With unmatched units | 40 | 25 | 15 |
| Physician units | 178 | 124 | 54 |
| Physician unmatched | 53 | 33 | 20 |
| Exact entire rosters | 36 | 31 | 5 |
| Matched units | 125 | 91 | 34 |
| Both with no units | 0 | 0 | 0 |
| Matched and both included | 82 | 62 | 20 |
| Investigator units | 146 | 102 | 44 |
| Investigator unmatched | 21 | 11 | 10 |

| Measure | All extension records | Extension S2 | Interleaved S3/S4 |
| --- | --- | --- | --- |
| Disputed registrations | 75 | 55 | 20 |
| Dispute rows | 217 | 156 | 61 |
| Unscored among jointly included pairs | 0 | 0 | 0 |

Trial eligibility uses all registrations. Roster agreement requires every listed unit to align uniquely. Mechanism and endpoint axes use valid paired units included by both coders. The frozen stage 1–2 summary records 40 cases requiring a complete roster, 2 substantive roster disagreements and 38 unresolved roster items. These are separate counters.

#### eTable 10. Preadjudication agreement, including collapsed E sensitivity

| Sample / axis | Agree/N | Raw | κ | AC1 full | AC1 seen | PABAK K | PABAK 2Po−1 |
| --- | --- | --- | --- | --- | --- | --- | --- |
| All extension records / E axis | 71/82 | 86.6% | 0.838 | 0.848 | 0.848 | 0.847 | 0.732 |
| All extension records / E1a | 81/82 | 98.8% | 0.828 | 0.987 | 0.987 | 0.982 | 0.976 |
| All extension records / M axis | 76/82 | 92.7% | 0.875 | 0.909 | 0.897 | 0.902 | 0.854 |
| All extension records / Trial eligibility | 76/76 | 100.0% | 1.000 | 1.000 | 1.000 | 1.000 | 1.000 |
| All extension records / Collapsed E | 72/82 | 87.8% | 0.813 | 0.860 | 0.860 | 0.854 | 0.756 |
| Extension S2 / E axis | 51/62 | 82.3% | 0.783 | 0.799 | 0.799 | 0.797 | 0.645 |
| Extension S2 / E1a | 61/62 | 98.4% | 0.826 | 0.983 | 0.983 | 0.976 | 0.968 |
| Extension S2 / M axis | 56/62 | 90.3% | 0.811 | 0.883 | 0.870 | 0.871 | 0.806 |
| Extension S2 / Trial eligibility | 56/56 | 100.0% | 1.000 | 1.000 | 1.000 | 1.000 | 1.000 |
| Extension S2 / Collapsed E | 52/62 | 83.9% | 0.776 | 0.812 | 0.812 | 0.806 | 0.677 |
| Interleaved S3/S4 / E axis | 20/20 | 100.0% | 1.000 | 1.000 | 1.000 | 1.000 | 1.000 |
| Interleaved S3/S4 / E1a | 20/20 | 100.0% | NE | 1.000 | NE | 1.000 | 1.000 |
| Interleaved S3/S4 / M axis | 20/20 | 100.0% | 1.000 | 1.000 | 1.000 | 1.000 | 1.000 |
| Interleaved S3/S4 / Trial eligibility | 20/20 | 100.0% | NE | 1.000 | NE | 1.000 | 1.000 |
| Interleaved S3/S4 / Collapsed E | 20/20 | 100.0% | 1.000 | 1.000 | 1.000 | 1.000 | 1.000 |

NE indicates not estimable. AC1 full uses the predefined categories and AC1 seen uses observed categories. The collapsed E sensitivity combines E2, E3 and E_SINGLE_UNMAPPED. The first-wave gate is shown in eTable 1. With unmatched included units counted as disagreements, extension results were as follows.

| Sample | Unmatched added | N | M raw | E raw |
| --- | --- | --- | --- | --- |
| All extension records | 4 | 86 | 88.4% | 82.6% |
| Extension S2 | 2 | 64 | 87.5% | 79.7% |
| Interleaved S3/S4 | 2 | 22 | 90.9% | 90.9% |

#### E1a positive agreement

| Sample | Unknown policy | Pairs | Both yes | Inv. only | Phys. only | 2YA+YD | Agreement |
| --- | --- | --- | --- | --- | --- | --- | --- |
| All extension records | Exclude any unknown | 81 | 2 | 0 | 0 | 4 | 100.0% |
| All extension records | Yes vs unknown disagrees | 82 | 2 | 0 | 1 | 5 | 80.0% |
| Extension S2 | Exclude any unknown | 61 | 2 | 0 | 0 | 4 | 100.0% |
| Extension S2 | Yes vs unknown disagrees | 62 | 2 | 0 | 1 | 5 | 80.0% |
| Interleaved S3/S4 | Exclude any unknown | 20 | 0 | 0 | 0 | 0 | NE |
| Interleaved S3/S4 | Yes vs unknown disagrees | 20 | 0 | 0 | 0 | 0 | NE |

YA is the number of pairs both coders rated yes. YD is the number with one yes. Pairs containing an unknown were 1 overall, 1 in extension S2, and 0 in interleaved S3/S4.

#### Supplementary whole-extension recodings

| Axis | Agree/N | Raw | κ | AC1 full | AC1 seen | PABAK K | PABAK 2Po−1 |
|---|---|---|---|---|---|---|---|
| M1 vs other | 77/82 | 93.9% | 0.877 | 0.879 | 0.879 | 0.878 | 0.878 |
| E1a yes / no / unknown | 81/82 | 98.8% | 0.828 | 0.987 | 0.987 | 0.982 | 0.976 |

### eTable 11. Preadjudication confusion matrices

Rows are the investigator’s labels and columns are the physician’s labels. Matrices retain the predefined categories, including empty rows and columns. SPK indicates E_SPK, UNMAP is E_SINGLE_UNMAPPED, Other is E_OTHER, and Unk is E_UNKNOWN or the matching axis-specific unknown where indicated. The collapsed matrix uses Single for the pooled single-disease categories.

#### All extension records

##### Trial eligibility

| | Include | Exclude | Unk | Total |
|---|---|---|---|---|
| Include | 75 | 0 | 0 | 75 |
| Exclude | 0 | 0 | 0 | 0 |
| Unk | 0 | 0 | 1 | 1 |
| Total | 75 | 0 | 1 | 76 |

##### M axis

| | M1 | M2 | M_NONE | M_UNK | Total |
|---|---|---|---|---|---|
| M1 | 35 | 2 | 0 | 2 | 39 |
| M2 | 0 | 35 | 0 | 1 | 36 |
| M_NONE | 0 | 0 | 0 | 0 | 0 |
| M_UNK | 1 | 0 | 0 | 6 | 7 |
| Total | 36 | 37 | 0 | 9 | 82 |

##### E axis

| | E1a | E1b | E2 | E3 | UNMAP | SPK | Other | Unk | Total |
|---|---|---|---|---|---|---|---|---|---|
| E1a | 2 | 0 | 0 | 0 | 0 | 0 | 0 | 0 | 2 |
| E1b | 0 | 2 | 0 | 0 | 0 | 0 | 1 | 0 | 3 |
| E2 | 0 | 0 | 11 | 0 | 0 | 0 | 1 | 0 | 12 |
| E3 | 0 | 0 | 0 | 15 | 1 | 0 | 1 | 0 | 17 |
| UNMAP | 0 | 0 | 0 | 0 | 13 | 0 | 3 | 0 | 16 |
| SPK | 0 | 0 | 0 | 0 | 0 | 15 | 0 | 0 | 15 |
| Other | 0 | 0 | 0 | 0 | 0 | 1 | 13 | 0 | 14 |
| Unk | 1 | 0 | 0 | 0 | 0 | 0 | 2 | 0 | 3 |
| Total | 3 | 2 | 11 | 15 | 14 | 16 | 21 | 0 | 82 |

### E1a

| | Yes | No | Unk | Total |
|---|---|---|---|---|
| Yes | 2 | 0 | 0 | 2 |
| No | 0 | 79 | 0 | 79 |
| Unk | 1 | 0 | 0 | 1 |
| Total | 3 | 79 | 0 | 82 |

#### Collapsed E

| | E1a | E1b | Single | SPK | Other | Unk | Total |
|---|---|---|---|---|---|---|---|
| E1a | 2 | 0 | 0 | 0 | 0 | 0 | 2 |
| E1b | 0 | 2 | 0 | 0 | 1 | 0 | 3 |
| Single | 0 | 0 | 40 | 0 | 5 | 0 | 45 |
| SPK | 0 | 0 | 0 | 15 | 0 | 0 | 15 |
| Other | 0 | 0 | 0 | 1 | 13 | 0 | 14 |
| Unk | 1 | 0 | 0 | 0 | 2 | 0 | 3 |
| Total | 3 | 2 | 40 | 16 | 21 | 0 | 82 |

### Extension S2

#### Trial eligibility

| | Include | Exclude | Unk | Total |
|---|---|---|---|---|
| Include | 55 | 0 | 0 | 55 |
| Exclude | 0 | 0 | 0 | 0 |
| Unk | 0 | 0 | 1 | 1 |
| Total | 55 | 0 | 1 | 56 |

#### M axis

| | M1 | M2 | M_NONE | M_UNK | Total |
|---|---|---|---|---|---|
| M1 | 35 | 2 | 0 | 2 | 39 |
| M2 | 0 | 20 | 0 | 1 | 21 |
| M_NONE | 0 | 0 | 0 | 0 | 0 |
| M_UNK | 1 | 0 | 0 | 1 | 2 |
| Total | 36 | 22 | 0 | 4 | 62 |

#### E axis

| | E1a | E1b | E2 | E3 | UNMAP | SPK | Other | Unk | Total |
|---|---|---|---|---|---|---|---|---|---|
| E1a | 2 | 0 | 0 | 0 | 0 | 0 | 0 | 0 | 2 |
| E1b | 0 | 2 | 0 | 0 | 0 | 0 | 1 | 0 | 3 |
| E2 | 0 | 0 | 7 | 0 | 0 | 0 | 1 | 0 | 8 |
| E3 | 0 | 0 | 0 | 5 | 1 | 0 | 1 | 0 | 7 |
| UNMAP | 0 | 0 | 0 | 0 | 9 | 0 | 3 | 0 | 12 |
| SPK | 0 | 0 | 0 | 0 | 0 | 13 | 0 | 0 | 13 |
| Other | 0 | 0 | 0 | 0 | 0 | 1 | 13 | 0 | 14 |
| Unk | 1 | 0 | 0 | 0 | 0 | 0 | 2 | 0 | 3 |
| Total | 3 | 2 | 7 | 5 | 10 | 14 | 21 | 0 | 62 |

## E1a

| | Yes | No | Unk | Total |
|---|---|---|---|---|
| Yes | 2 | 0 | 0 | 2 |
| No | 0 | 59 | 0 | 59 |
| Unk | 1 | 0 | 0 | 1 |
| Total | 3 | 59 | 0 | 62 |

#### Collapsed E

| | E1a | E1b | Single | SPK | Other | Unk | Total |
|---|---|---|---|---|---|---|---|
| E1a | 2 | 0 | 0 | 0 | 0 | 0 | 2 |
| E1b | 0 | 2 | 0 | 0 | 1 | 0 | 3 |

| | E1a | E1b | Single | SPK | Other | Unk | Total |
|---|---|---|---|---|---|---|---|
| Single | 0 | 0 | 22 | 0 | 5 | 0 | 27 |
| SPK | 0 | 0 | 0 | 13 | 0 | 0 | 13 |
| Other | 0 | 0 | 0 | 1 | 13 | 0 | 14 |
| Unk | 1 | 0 | 0 | 0 | 2 | 0 | 3 |
| Total | 3 | 2 | 22 | 14 | 21 | 0 | 62 |

#### Interleaved S3/S4

##### Trial eligibility

| | Include | Exclude | Unk | Total |
|---|---|---|---|---|
| Include | 20 | 0 | 0 | 20 |
| Exclude | 0 | 0 | 0 | 0 |
| Unk | 0 | 0 | 0 | 0 |
| Total | 20 | 0 | 0 | 20 |

##### M axis

| | M1 | M2 | M_NONE | M_UNK | Total |
|---|---|---|---|---|---|
| M1 | 0 | 0 | 0 | 0 | 0 |
| M2 | 0 | 15 | 0 | 0 | 15 |
| M_NONE | 0 | 0 | 0 | 0 | 0 |
| M_UNK | 0 | 0 | 0 | 5 | 5 |
| Total | 0 | 15 | 0 | 5 | 20 |

##### E axis

| | E1a | E1b | E2 | E3 | UNMAP | SPK | Other | Unk | Total |
|---|---|---|---|---|---|---|---|---|---|
| E1a | 0 | 0 | 0 | 0 | 0 | 0 | 0 | 0 | 0 |
| E1b | 0 | 0 | 0 | 0 | 0 | 0 | 0 | 0 | 0 |
| E2 | 0 | 0 | 4 | 0 | 0 | 0 | 0 | 0 | 4 |
| E3 | 0 | 0 | 0 | 10 | 0 | 0 | 0 | 0 | 10 |
| UNMAP | 0 | 0 | 0 | 0 | 4 | 0 | 0 | 0 | 4 |
| SPK | 0 | 0 | 0 | 0 | 0 | 2 | 0 | 0 | 2 |
| Other | 0 | 0 | 0 | 0 | 0 | 0 | 0 | 0 | 0 |
| Unk | 0 | 0 | 0 | 0 | 0 | 0 | 0 | 0 | 0 |
| Total | 0 | 0 | 4 | 10 | 4 | 2 | 0 | 0 | 20 |

### E1a

| | Yes | No | Unk | Total |
|---|---|---|---|---|
| Yes | 0 | 0 | 0 | 0 |
| No | 0 | 20 | 0 | 20 |
| Unk | 0 | 0 | 0 | 0 |
| Total | 0 | 20 | 0 | 20 |

##### Collapsed E

| | E1a | E1b | Single | SPK | Other | Unk | Total |
|---|---|---|---|---|---|---|---|
| E1a | 0 | 0 | 0 | 0 | 0 | 0 | 0 |
| E1b | 0 | 0 | 0 | 0 | 0 | 0 | 0 |
| Single | 0 | 0 | 18 | 0 | 0 | 0 | 18 |
| SPK | 0 | 0 | 0 | 2 | 0 | 0 | 2 |
| Other | 0 | 0 | 0 | 0 | 0 | 0 | 0 |

| | E1a | E1b | Single | SPK | Other | Unk | Total |
|---|---|---|---|---|---|---|---|
| Unk | 0 | 0 | 0 | 0 | 0 | 0 | 0 |
| Total | 0 | 0 | 18 | 2 | 0 | 0 | 20 |

#### Whole-extension supplementary recodings

#### M1 vs other

| | M1 | Other | Total |
|---|---|---|---|
| M1 | 35 | 4 | 39 |
| Other | 1 | 42 | 43 |
| Total | 36 | 46 | 82 |

#### E1a yes / no / unknown

| | Yes | No | Unk | Total |
|---|---|---|---|---|
| Yes | 2 | 0 | 0 | 2 |
| No | 0 | 79 | 0 | 79 |
| Unk | 1 | 0 | 0 | 1 |
| Total | 3 | 79 | 0 | 82 |

#### eTable 12. Adjudicated counts by wave and stratum

| Sample | Audit N | Done | V1 | Units E/M/J | NCTs E/M/J | Unit J/M | NCT J/M |
|---|---|---|---|---|---|---|---|
| First wave S1 | 5 | 5 | 5 | 4 / 1 / 1 | 4 / 1 / 1 | 100.0% | 100.0% |
| First wave S2 | 25 | 25 | 25 | 17 / 9 / 2 | 14 / 8 / 2 | 22.2% | 25.0% |
| Extension S2 | 56 | 56 | 56 | 48 / 29 / 3 | 41 / 24 / 3 | 10.3% | 12.5% |
| Both waves S2 | 81 | 81 | 81 | 65 / 38 / 5 | 55 / 32 / 5 | 13.2% | 15.6% |
| Both waves S1+S2 | 86 | 86 | 86 | 69 / 39 / 6 | 59 / 33 / 6 | 15.4% | 18.2% |
| Extension S3 | 11 | 11 | 11 | 2 / 0 / 0 | 2 / 0 / 0 | NE | NE |
| Extension S4 | 9 | 9 | 9 | 5 / 0 / 0 | 5 / 0 / 0 | NE | NE |
| First wave S3 | 30 | 30 | 30 | 8 / 0 / 0 | 7 / 0 / 0 | NE | NE |
| First wave S4 | 80 | 80 | 80 | 42 / 0 / 0 | 41 / 0 / 0 | NE | NE |

E, M and J denote eligible, confirmed M1 and joint M1/E1a on the same unit. Both-waves rows reflect mixed procedures. The first-wave rows use locked values and the extension rows are post hoc. All registrations in this table had both references by final adjudication. Availability during independent coding was zero in the first wave and complete in the extension.

#### Verification denominators and roster availability

| Sample | Wave of agreement | Trial and roster N | Matched units | Valid M/E/E1a pairs | Unresolved rosters |
|---|---|---|---|---|---|
| First wave S1 | First | 5 | 1 | 1 / 1 / 1 | 0 |
| First wave S2 | First | 25 | 18 | 18 / 18 / 18 | 0 |
| Extension S2 | Extension | 56 | 91 | 62 / 62 / 62 | 1 |
| Both waves S2 | Extension | 56 | 91 | 62 / 62 / 62 | 1 |
| Both waves S2 | First | 25 | 18 | 18 / 18 / 18 | 1 |
| Both waves S1+S2 | Extension | 56 | 91 | 62 / 62 / 62 | 1 |
| Both waves S1+S2 | First | 30 | 19 | 19 / 19 / 19 | 1 |
| Extension S3 | Extension | 11 | 18 | 11 / 11 / 11 | 0 |
| Extension S4 | Extension | 9 | 16 | 9 / 9 / 9 | 0 |

Agreement denominators for first-wave S3 and S4 are not separately available in the extension aggregate. The original first-wave agreement table covers its registered analysis set.

#### eTable 13. Original retrieval paths

The exclusive route order is B, A focus without B, and A common only. The raw combination counts are shown separately. Additional C retrieval identifies overlap retained in the main frame.

| Sample | Raw route combinations and audited registration counts | Additional C |
| --- | --- | --- |
| First wave S1 | A_common (2), A_focus (3) | 0 |
| First wave S2 | A_common (7), A_common+A_focus (2), A_focus (14), A_focus+B (2) | 5 |
| Extension S2 | A_common (16), A_common+A_focus (4), A_focus (35), A_focus+B (1) | 10 |
| Both waves S2 | A_common (23), A_common+A_focus (6), A_focus (49), A_focus+B (3) | 15 |
| Both waves S1+S2 | A_common (25), A_common+A_focus (6), A_focus (52), A_focus+B (3) | 15 |
| Extension S3 | A_common (11) | 0 |
| Extension S4 | A_common (6), A_common+A_focus (3) | 0 |
| First wave S3 | A_common (23), A_common+A_focus (3), A_focus (2), B (2) | 0 |
| First wave S4 | A_common (64), A_common+A_focus (12), A_focus (1), B (3) | 0 |

| Sample | Exclusive path | Audited | Units E/M/J | NCTs E/M/J | Unit J/M | NCT J/M |
| --- | --- | --- | --- | --- | --- | --- |
| First wave S1 | A_common_only | 2 | 1 / 0 / 0 | 1 / 0 / 0 | NE | NE |
| First wave S1 | A_focus_no_B | 3 | 3 / 1 / 1 | 3 / 1 / 1 | 100.0% | 100.0% |
| First wave S1 | B | 0 | 0 / 0 / 0 | 0 / 0 / 0 | NE | NE |
| First wave S2 | A_common_only | 7 | 4 / 2 / 1 | 4 / 2 / 1 | 50.0% | 50.0% |
| First wave S2 | A_focus_no_B | 16 | 11 / 7 / 1 | 8 / 6 / 1 | 14.3% | 16.7% |
| First wave S2 | B | 2 | 2 / 0 / 0 | 2 / 0 / 0 | NE | NE |
| Extension S2 | A_common_only | 16 | 16 / 7 / 0 | 14 / 7 / 0 | 0.0% | 0.0% |
| Extension S2 | A_focus_no_B | 39 | 31 / 22 / 3 | 26 / 17 / 3 | 13.6% | 17.6% |
| Extension S2 | B | 1 | 1 / 0 / 0 | 1 / 0 / 0 | NE | NE |
| Both waves S2 | A_common_only | 23 | 20 / 9 / 1 | 18 / 9 / 1 | 11.1% | 11.1% |
| Both waves S2 | A_focus_no_B | 55 | 42 / 29 / 4 | 34 / 23 / 4 | 13.8% | 17.4% |
| Both waves S2 | B | 3 | 3 / 0 / 0 | 3 / 0 / 0 | NE | NE |
| Both waves S1+S2 | A_common_only | 25 | 21 / 9 / 1 | 19 / 9 / 1 | 11.1% | 11.1% |
| Both waves S1+S2 | A_focus_no_B | 58 | 45 / 30 / 5 | 37 / 24 / 5 | 16.7% | 20.8% |
| Both waves S1+S2 | B | 3 | 3 / 0 / 0 | 3 / 0 / 0 | NE | NE |
| Extension S3 | A_common_only | 11 | 2 / 0 / 0 | 2 / 0 / 0 | NE | NE |
| Extension S3 | A_focus_no_B | 0 | 0 / 0 / 0 | 0 / 0 / 0 | NE | NE |
| Extension S3 | B | 0 | 0 / 0 / 0 | 0 / 0 / 0 | NE | NE |
| Extension S4 | A_common_only | 6 | 3 / 0 / 0 | 3 / 0 / 0 | NE | NE |
| Extension S4 | A_focus_no_B | 3 | 2 / 0 / 0 | 2 / 0 / 0 | NE | NE |
| Extension S4 | B | 0 | 0 / 0 / 0 | 0 / 0 / 0 | NE | NE |
| First wave S3 | A_common_only | 23 | 8 / 0 / 0 | 7 / 0 / 0 | NE | NE |
| First wave S3 | A_focus_no_B | 5 | 0 / 0 / 0 | 0 / 0 / 0 | NE | NE |
| First wave S3 | B | 2 | 0 / 0 / 0 | 0 / 0 / 0 | NE | NE |
| First wave S4 | A_common_only | 64 | 29 / 0 / 0 | 28 / 0 / 0 | NE | NE |
| First wave S4 | A_focus_no_B | 13 | 10 / 0 / 0 | 10 / 0 / 0 | NE | NE |
| First wave S4 | B | 3 | 3 / 0 / 0 | 3 / 0 / 0 | NE | NE |

#### Descriptive S2 standardization to the complete S2 frame

The event rate is the number of registrations with an eligible, confirmed M1 or joint unit divided by all audited registrations on that path in that wave. The common path weights are A_common_only 23/81, A_focus_no_B 55/81, B 1/27. All positive-weight paths are represented in both waves.

| S2 wave | Standardized eligible rate | Standardized M1 rate | Standardized joint rate |
| --- | --- | --- | --- |
| Extension S2 | 73.82% | 42.02% | 5.22% |
| First wave S2 | 53.88% | 33.58% | 8.30% |

#### eTable 14. Unknown assignments and fixed-rule dispositions

| Sample | Level | Eligible range | M1 denominator | Joint range | Feasible ratio extrema |
| --- | --- | --- | --- | --- | --- |
| First wave S1 | units | 4–4 | 1–4 | 1–4 | 100.00%–100.00% |
| First wave S1 | NCTs | 4–4 | 1–4 | 1–4 | 100.00%–100.00% |
| First wave S2 | units | 17–20 | 9–14 | 2–2 | 14.29%–22.22% |
| First wave S2 | NCTs | 14–16 | 8–10 | 2–2 | 20.00%–25.00% |
| Extension S2 | units | 48–52 | 29–33 | 3–3 | 9.09%–10.34% |
| Extension S2 | NCTs | 41–44 | 24–28 | 3–3 | 10.71%–12.50% |
| Both waves S2 | units | 65–72 | 38–47 | 5–5 | 10.64%–13.16% |
| Both waves S2 | NCTs | 55–60 | 32–38 | 5–5 | 13.16%–15.63% |
| Both waves S1+S2 | units | 69–76 | 39–51 | 6–9 | 12.50%–21.43% |
| Both waves S1+S2 | NCTs | 59–64 | 33–42 | 6–9 | 15.38%–25.00% |
| Extension S3 | units | 2–2 | 0–0 | 0–0 | NE |
| Extension S3 | NCTs | 2–2 | 0–0 | 0–0 | NE |
| Extension S4 | units | 5–5 | 0–0 | 0–0 | NE |
| Extension S4 | NCTs | 5–5 | 0–0 | 0–0 | NE |
| First wave S3 | units | 8–12 | 0–6 | 0–0 | 0.00%–0.00% |
| First wave S3 | NCTs | 7–9 | 0–3 | 0–0 | 0.00%–0.00% |
| First wave S4 | units | 42–43 | 0–6 | 0–0 | 0.00%–0.00% |
| First wave S4 | NCTs | 41–42 | 0–6 | 0–0 | 0.00%–0.00% |

The endpoints of the numerator and denominator ranges may come from different feasible assignments. Ratio extrema use joint evidence-compatible assignments with positive denominators. Beyond the documented roster the range cannot be identified. The first-wave strata are shown here descriptively within the extension plan.

| Sample | Case reasons | Unit reasons (may overlap) |
| --- | --- | --- |
| First wave S1 | None recorded | M unknown (4) |
| First wave S2 | None recorded | M unknown (5), same-version conflict affecting E1a (2), route unknown (3) |
| Extension S2 | unit roster unresolved (1), trial eligibility unknown (1) | E category unknown (3), M unknown (3), endpoint applicability unknown (4), unit eligibility unknown (2), same-version conflict affecting E1a (1), unit roster unresolved (1), trial eligibility unknown (1), route unknown (4) |
| Both waves S2 | unit roster unresolved (1), trial eligibility unknown (1) | E category unknown (3), M unknown (8), endpoint applicability unknown (4), unit eligibility unknown (2), same-version conflict affecting E1a (3), unit roster unresolved (1), trial eligibility unknown (1), route unknown (7) |
| Both waves S1+S2 | unit roster unresolved (1), trial eligibility unknown (1) | E category unknown (3), M unknown (12), endpoint applicability unknown (4), unit eligibility unknown (2), same-version conflict affecting E1a (3), unit roster unresolved (1), trial eligibility unknown (1), route unknown (7) |
| Extension S3 | None recorded | M unknown (2) |
| Extension S4 | None recorded | M unknown (3) |
| First wave S3 | None recorded | M unknown (14), route unknown (4) |
| First wave S4 | None recorded | E1a unknown (1), E category unknown (1), M unknown (37), route unknown (1) |

##### Fixed-rule dispositions by units

| Sample | Confirmed M1 | Potential M1 | Confirmed joint | Potential joint |
| --- | --- | --- | --- | --- |
| First wave S1 | 1 / 0 / 0 / 0 | 1 / 0 / 2 / 0 | 0 / 0 / 1 / 0 | 0 / 0 / 3 / 0 |
| First wave S2 | 5 / 0 / 4 / 0 | 0 / 0 / 3 / 2 | 0 / 2 / 0 / 0 | 0 / 0 / 0 / 0 |
| Extension S2 | 14 / 0 / 13 / 2 | 0 / 0 / 2 / 2 | 0 / 2 / 1 / 0 | 0 / 0 / 0 / 0 |
| Both waves S2 | 19 / 0 / 17 / 2 | 0 / 0 / 5 / 4 | 0 / 4 / 1 / 0 | 0 / 0 / 0 / 0 |

| Sample | Confirmed M1 | Potential M1 | Confirmed joint | Potential joint |
| --- | --- | --- | --- | --- |
| Both waves S1+S2 | 20 / 0 / 17 / 2 | 1 / 0 / 7 / 4 | 0 / 4 / 2 / 0 | 0 / 0 / 3 / 0 |
| Extension S3 | 0 / 0 / 0 / 0 | 0 / 0 / 0 / 0 | 0 / 0 / 0 / 0 | 0 / 0 / 0 / 0 |
| Extension S4 | 0 / 0 / 0 / 0 | 0 / 0 / 0 / 0 | 0 / 0 / 0 / 0 | 0 / 0 / 0 / 0 |
| First wave S3 | 0 / 0 / 0 / 0 | 0 / 0 / 6 / 0 | 0 / 0 / 0 / 0 | 0 / 0 / 0 / 0 |
| First wave S4 | 0 / 0 / 0 / 0 | 0 / 4 / 0 / 2 | 0 / 0 / 0 / 0 | 0 / 0 / 0 / 0 |

##### Fixed-rule dispositions by NCTs

| Sample | Confirmed M1 | Potential M1 | Confirmed joint | Potential joint |
| --- | --- | --- | --- | --- |
| First wave S1 | 1 / 0 / 0 / 0 | 1 / 0 / 2 / 0 | 0 / 0 / 1 / 0 | 0 / 0 / 3 / 0 |
| First wave S2 | 5 / 0 / 3 / 0 | 0 / 0 / 2 / 1 | 0 / 2 / 0 / 0 | 0 / 0 / 0 / 0 |
| Extension S2 | 11 / 0 / 13 / 2 | 0 / 0 / 2 / 2 | 0 / 2 / 1 / 0 | 0 / 0 / 0 / 0 |
| Both waves S2 | 16 / 0 / 16 / 2 | 0 / 0 / 4 / 3 | 0 / 4 / 1 / 0 | 0 / 0 / 0 / 0 |
| Both waves S1+S2 | 17 / 0 / 16 / 2 | 1 / 0 / 6 / 3 | 0 / 4 / 2 / 0 | 0 / 0 / 3 / 0 |
| Extension S3 | 0 / 0 / 0 / 0 | 0 / 0 / 0 / 0 | 0 / 0 / 0 / 0 | 0 / 0 / 0 / 0 |
| Extension S4 | 0 / 0 / 0 / 0 | 0 / 0 / 0 / 0 | 0 / 0 / 0 / 0 | 0 / 0 / 0 / 0 |
| First wave S3 | 0 / 0 / 0 / 0 | 0 / 0 / 3 / 0 | 0 / 0 / 0 / 0 | 0 / 0 / 0 / 0 |
| First wave S4 | 0 / 0 / 0 / 0 | 0 / 4 / 0 / 2 | 0 / 0 / 0 / 0 | 0 / 0 / 0 / 0 |

Within each entry the order is fixed detected, fixed not detected, fixed indeterminate, and no reliable match. For registration summaries a registration can contribute to more than one disposition when it has multiple units. Potential positives are separate from confirmed positives.

#### eTable 15. Exploratory conditional full-frame analysis

The estimate conditions on 196 previously verified or fully audited registrations as the fixed human contribution. The new S3 and S4 draws bring the number of unique audited main-frame registrations to 216. Columns headed E/M/J refer to eligible, confirmed M1 and joint units.

| Residual stratum | R / m | Fixed census E/M/J | Sample human E/M/J | Sample fixed E/M/J | Residual sum E/M/J |
| --- | --- | --- | --- | --- | --- |
| S3 | 1047 / 11 | 85 / 0 / 0 | 2 / 0 / 0 | 0 / 0 / 0 | 2 / 0 / 0 |
| S4 | 607 / 9 | 315 / 0 / 0 | 5 / 0 / 0 | 5 / 0 / 0 | 0 / 0 / 0 |

| Contribution | Signed correction E/M/J | Corrected units E/M/J | Sample residual $s^2$ E/M/J | Design variance E/M/J |
| --- | --- | --- | --- | --- |
| S3 | 190.364 / 0.000 / 0.000 | 275.364 / 0.000 / 0.000 | 0.163636 / 0 / 0 | 16135.914 / 0 / 0 |
| S4 | 0.000 / 0.000 / 0.000 | 315.000 / 0.000 / 0.000 | 0 / 0 / 0 | 0 / 0 / 0 |
| Fixed human K | — | 119 / 39 / 6 | — | 0 / 0 / 0 |
| Full frame | — | 709.364 / 39.000 / 6.000 | — | 16135.914 / 0.000 / 0.000 |

Unclipped diagnostic linearization ranges for eligible, M1 and joint unit totals were 460.39 to 958.33; 39.00 to 39.00; 6.00 to 6.00. The diagnostic ratio range was 15.38% to 15.38%. These ranges are reported for transparency under the sparse rule.

The corrected eligible total is 7803/11 units. Corrected M1 and joint totals are 39 and 6, giving 15.38%. Paired residual sample variances in both strata and the ratio design variance are zero. The eligible-total design variance is nonzero and comes from S3. The sparse rule was triggered because relevant noncensus event counts for M1 and joint were at most 4 (zero in each residual sample). Eligible events occurred in 2 S3 and 5 S4 sample registrations. The zero ratio variance is diagnostic. A formal unit-level interval could not be established without verified finite unit support.

| Stratum | R | m | Observed x | K upper | K upper − x | Tail at K upper |
| --- | --- | --- | --- | --- | --- | --- |
| S3 | 1047 | 11 | 0 | 296 | 296 | 0.025326 |
| S4 | 607 | 9 | 0 | 202 | 202 | 0.025433 |

$M = 33$ audited M1-positive registrations, $J = 6$ audited joint-positive registrations and $U = 498$ as the simultaneous residual upper count. With a one-sided alpha of .025 per stratum, the compatible NCT-level range [J/(M+U), (J+U)/(M+U)] is 1.13% to 94.92%. This is a mixed-procedure conditional analysis of the confirmed NCT classifications. Unknown-category assignments are reported separately.

#### eTable 16. Descriptions outside the registered extension

##### Primary outcome classes among confirmed M1 units

| Class | First-wave main frame | Extension |
| --- | --- | --- |
| E1a Cross-disease clinical or general function | 3 | 3 |
| E1b Global biological aging | 0 | 0 |
| E2 Single disease, Chang match | 0 | 5 |
| E3 Single disease, confirmed outside Chang | 0 | 2 |
| E_SINGLE_UNMAPPED Single disease, unresolved mapping | 1 | 2 |
| E_SPK Safety, PK, or target engagement | 2 | 5 |
| E_OTHER Other | 4 | 10 |
| E_UNKNOWN Unknown | 0 | 2 |
| Confirmed M1 units | 10 | 29 |

The E2 fractions were 0.00% and 17.24% of confirmed M1 units, retaining outcome-unknown units in the denominators. The E-axis composition differs in scope and procedure by wave.

##### Overlap with the Angioni et al review

Angioni et al (doi:10.1016/j.lanhl.2026.100943) included 193 unique trials. Their review classified 152 (79%) as disease-treatment trials and 7 as explicitly targeting aging or healthspan. The frozen frame overlapped 24 review trials overall and 4 category A trials. Among the 3 category A trials outside the frame, 1 was first posted after the window, 1 had a combination-product intervention type in the frozen registry evidence, and 1 had an indeterminate reason. A window-compatible date alone does not establish a retrieval miss.

Data sources for the extension tables were the frozen k8qdp registered aggregate, the whole-extension preadjudication aggregate, the post-lock descriptions outside registration, and the aggregate Angioni overlap summary.

### STROBE Cross Sectional Reporting Checklist

Item numbering follows the STROBE cross-sectional statement. Locations refer to the submitted manuscript and this supplement.

| Item | Topic | Location and status |
| --- | --- | --- |
| 1a–b | Design and summary | Abstract Design and Results. The study design is named in the abstract and the title describes the question and evaluation.<br>Identify the registered first-wave estimate and agreement limitation first, then label the extension post hoc. |
| 2 | Background and rationale | Introduction, paragraphs 1–3. |
| 3 | Objectives and prespecified questions | Abstract Objective and Introduction, final paragraph.<br>The post hoc extension completed S1/S2 coverage and had an exploratory conditional full-frame target. |
| 4 | Study design | Methods, Design and candidate frame.<br>The extension is a second, post hoc wave. See extension eMethods. |

| Item | Topic | Location and status |
| --- | --- | --- |
| 5 | Setting and dates | Methods, Design and candidate frame. eTable 8 gives extraction and coding dates.<br>Extension eMethods gives the sampling sequence, time evidence and the registration timing deviation. |
| 6a–b | Selection and matching | Methods, Candidate frame and probability verification. Registration records were sampled by strata. No matched participant design.<br>Extension eMethods gives the S2 census and independently drawn residual S3/S4 samples. |
| 7 | Variables and definitions | Methods, Intervention units and outcome definitions. eMethods and frozen manual.<br>Extension eMethods defines unchanged categories, joint unit and NCT outcomes, and coding procedures. |
| 8 | Sources and measurement | Versioned registry and prompts in eMethods. Model and human coding received the same underlying source version.<br>Extension eMethods describes differences in standalone reference access and language support. |
| 9 | Bias | Methods and Limitations. Probability verification, masking, registry scope and correlated model errors.<br>Extension eMethods and eTables 9–11 report masking, prior exposure and separate agreement. |
| 10 | Study size | Methods, Probability verification. Fixed 140 plus 10 audit. eTable 8 gives expansion decision.<br>Extension sampling is detailed in eMethods and eTable 12. The originally planned conditional expansion was declined. |
| 11 | Quantitative variables | Methods, Statistical analysis. Weighted totals, categorical rules and partial dates in eMethods.<br>eTables 12–15 report NCT/unit measures and confirmed and feasible assignment conventions. |
| 12a | Statistical methods | Methods, Statistical analysis. eMethods and eTables 1–4 give residual correction and inference.<br>Extension conditional residual correction and sparse inference are in eMethods and eTable 15. |
| 12b | Subgroups and interactions | eTable 2 gives prespecified eligibility, prior-pilot and control diagnostics. No interaction model.<br>Retrieval path breakdowns and S2 standardization appear in eTable 13. |
| 12c | Missing data | Methods, Statistical analysis. Unknown scenarios, source coverage and response handling in eTables 1–3 and 6.<br>eTable 14 distinguishes unknown categories, roster limitations and compatible assignments. |
| 12d | Cross-sectional sampling | Methods, Probability verification and eTable 1. Inverse inclusion probabilities and finite population correction.<br>Extension inclusion probabilities and finite population correction appear in eMethods and eTable 15. |

| Item | Topic | Location and status |
| --- | --- | --- |
| 12e | Sensitivity analyses | Results and eTables 1–3.<br>eTables 10, 14 and 15 distinguish agreement sensitivities, unknown scenarios and conditional inference. |
| 13a–c | Selection counts and flow | Figure 1 and eTable 1. Disjoint frame counts, audit counts and pathway status before/after audit.<br>eTables 12–13 give separate wave counts, coverage and retrieval pathways. |
| 14a–c | Descriptive data | eTables 1–2 and 4–5 give trial and unit counts and unknowns. No patient characteristics or clinical follow-up were collected.<br>eTables 12–14 give registry and unit counts, coverage of sources and unknowns by wave. |
| 15 | Outcome data | Main Results and eTables 1–2. Known outcome counts and estimated totals.<br>eTable 12 gives the confirmed joint counts at both levels and eTable 16 the E categories. |
| 16a–c | Main results and uncertainty | Main Results and eTables 1–3. Weighted and unweighted counts, uncertainty and fraction denominators. No risk translation applies.<br>eTables 12, 14 and 15 report denominators, mixed-procedure counts and compatible ranges. |
| 17 | Other analyses | Prespecified and post hoc sections are separate. eTables 2–7 and eTable 8 decision timing.<br>eTables 9–15 are post hoc extension results. eTable 16 identifies the two descriptions outside its registration. |
| 18 | Key results | Abstract, Discussion, and Conclusions.<br>Report registered first-wave findings and its agreement limitation first. Extension counts are separately identified. |
| 19 | Limitations | Limitations. Sparse events, imperfect reference, frame coverage, language support and shared-provider models.<br>Extension eMethods documents reference access, exposure, incomplete language-tool evidence and timing verification. |
| 20 | Interpretation | Discussion. Fixed-rule findings, hypotheses and limits on post hoc interpretation.<br>Separate the first-wave design, mixed-procedure counts and exploratory conditional estimate. |
| 21 | Generalizability | Discussion and Limitations. Finite frozen registry frame and diagnostic-only controls.<br>S1/S2 census findings describe a model-enriched subframe. Sparse residual observations limit finite-frame inference. |
| 22 | Funding and roles | Article Information contains author completion fields. Funding source and role require confirmation. |

### TRIPOD LLM Reporting Checklist

Item numbering follows Gallifant and colleagues (Nature Medicine, 2025, Table 2). Scope is retrospective evaluation of existing language models for classification. Development, deployment and participant-level items are identified as applicable or outside the design.

| Item | Topic | Location and status |
| --- | --- | --- |
| 1 | Title | Names the outcomes, registry context and language-model validation. Exact model versions are in Methods. |
| 2 | Structured abstract | Abstract and Key Points give task, source, target, estimates, and primary limitations.<br>Abstract and Key Points distinguish the preregistered audit from the post hoc extension and the two procedures. |
| 3a–b | Rationale and intended use | Introduction and eMethods. Study concerns retrospective review of registry records by research staff.<br>Extension eMethods states the enriched audit objective and relationship to first-wave validation. |
| 4 | Objective | Abstract and last Introduction paragraph. Evaluation of existing models and frozen consensus, without model training.<br>The post hoc wave expands human verification of the frozen prediction frame. |
| 5a–e | Sources, dates and preprocessing | Methods and eMethods. Registry dates, inputs, original posting validation and missing inputs. Provider training corpus and dates unavailable.<br>Extension eMethods and eTable 12 report identical underlying source versions, coverage and evidence-access differences. |
| 6a | Names and versions | Methods and eMethods. Two exact snapshots and dates of formal inference. Last training dates unavailable.<br>Model snapshots and prediction locks are inherited from the first wave. There were no new inference calls. |
| 6b | Development details | Outside study scope. No architecture development, tuning, or model alignment was performed. |
| 6c–e | Prompts, settings and classifications | eMethods and frozen request files. Strict output schema, fixed settings, source verification, consensus logic and no probability threshold.<br>Extension uses the same fixed model rule and frozen predictions. |
| 7a–e | Performance and reference | Methods, Table 1, and eTables 1–2 and 6. Relevant classification metrics, expert agreement and comparative results. Generation-quality measures are outside the classification task.<br>eTables 9–11 report extension reference reliability. eTables 12–14 give confirmed and potential detections and dispositions. |
| 8a–c | Annotation and reviewers | Methods and eMethods. Two humans coded all 150, instructions came from v1.1, and agreement and provenance are preserved. One coder holds a PhD in genetics; the other is an ophthalmologist (MD, PhD).<br>Two coders independently covered all 76 extension registrations. Extension eMethods documents the staged locks, standalone references, role masking and prior exposure. |
| 9a–b | Prompt development | Earlier pilot and v1.1 rationale in eMethods and frozen documentation. Identical production prompts, no repair prompts. |

| Item | Topic | Location and status |
| --- | --- | --- |
| 10 | Summarization | Outside study scope. The evaluated task was registry classification. |
| 11 | Instruction tuning | Outside study scope. No study training or tuning. |
| 12 | Compute proxy | eMethods. API attempts, study dates, token caps and costs.<br>Extension relied on frozen predictions and incurred zero new model calls. |
| 13 | Ethics | Methods states use of registry design fields only. Institutional review board approval and informed consent were not sought because only public registry records were used. |
| 14a–b | Funding and disclosures | Article Information. No external funding; no conflicts of interest reported. |
| 14c–d | Protocol and registration | Methods and eTable 8. OSF vpfmh, status, time and hash-matched editorial copy.<br>Extension eMethods records k8qdp, the archive match, timing deviation and available verification. |
| 14e–f | Data and code access | Data Sharing Statement and eMethods. Public registry inputs, audit files held separately, reproducibility manifest and confirmation of study-data release terms.<br>Extension release is aggregate. The check supplement records verification evidence and file digests. |
| 15 | Patient and public involvement | No patients were recruited. There was no patient or public involvement. |
| 16a–d | Flow and evaluation sample | Figure 1 and eTables 1–2. Participant-level or EHR demographics and treatment-outcome distributions do not apply to registry design fields.<br>eTables 12–14 specify enrollment into this audit, both unit and registry denominators, pathway composition and unknown classifications. |
| 17 | Performance results | Table 1 and eTable 2. Raw and weighted denominators, interval targets, and unknown and error counts.<br>eTables 9–15 give separate extension coverage, agreement, mixed-procedure counts, conditional uncertainty and fixed-rule dispositions. |
| 18 | Model updating | No models were trained, updated, pooled with replacements, or redeployed.<br>No extension model updates or inference reruns. |
| 19a–c | Interpretation, limitations and data | Discussion and Limitations. Covers sparse outcomes, coverage, source ambiguity, prior exposure and shared model provenance.<br>Extension eMethods and eTables 12–15 document procedure differences, exposure, and sparse compatible ranges. |
| 19d–g | Use, oversight, and generalizability | Discussion and eMethods. Human confirmation is needed for this retrospective research task. No clinical deployment or patient decision-making was evaluated.<br>Distinguish registered first-wave validation and descriptive extension results. Interpret residual-frame estimates within the finite frame. |
